# Multimodal, At-home Sleep Monitoring in Children: Feasibility, Cross-modal Agreement, and Complementary Measures of Sleep and Rest–Activity Rhythms using Consumer Devices

**DOI:** 10.64898/2026.12.09.26369851

**Authors:** Abiola Saka, Meg Attwood, Julie Clayton, Joseph Rennie, Marianne B.M van den Bree, Zahraa Abdallah, Matt W. Jones

**Affiliations:** School of Engineering Mathematics and Technology, University of Bristol, Bristol, UK; School of Psychology and Neuroscience, University of Bristol, Bristol, UK; Division of Psychological Medicine and Clinical Neurosciences, Cardiff University, Cardiff, UK

**Keywords:** Paediatric sleep, consumer sleep technologies, actigraphy, rest–activity rhythms, feasibility, home-monitoring

## Abstract

**Study Objectives:** Consumer devices designed for adults afford opportunities to study children’s sleep. This pilot study evaluated the feasibility of concurrent home monitoring with consumer actigraphy, a wearable electroencephalography (EEG) headband and an electronic sleep diary in school-aged children, and agreement between them.

**Methods:** Thirty children aged 7–13 years were enrolled in a seven-day (eight-night) home study using a Fitbit Inspire 3, a Muse-S EEG headband and an electronic diary. Feasibility was assessed from device wear, data yield and family feedback; agreement was assessed with Bland–Altman analyses, generalised estimating equations and epoch-level staging comparisons.

**Results:** Twenty-six children completed the protocol. Only 97 of 165 Muse-S nights (59%) passed quality control. Headband and diary lights-off differed by 2.8 min (d = 0.08), and sleep-onset estimates differed by under 5 min across all three modalities (d ≤ 0.10); Fitbit records no bedtime, and its sleep-period start reflects sleep onset. Sleep offset agreed least, largely because 21% of headband recordings stopped before the child woke; excluding these, headband and diary wake times differed by 3.9 min. Fitbit and Muse-S sleep stages agreed moderately (*κ* = 0.40), and Fitbit scored 32 min more wake after sleep onset. No rest–activity measure was robustly associated with independently measured sleep.

**Conclusions:** Concurrent home monitoring was feasible, but wearing the EEG headband did not guarantee usable data. Similarly named measures differed across devices and are not interchangeable, and a second device helped explain lost data. Studies should report usable-data yield alongside device wear.

**Statement of Significance:** Consumer devices make it possible to monitor children’s sleep at home over several nights, but different devices capture different aspects of sleep and it is unclear how far they agree. This study shows that a wrist-worn activity tracker, an EEG headband and an electronic diary can be used together at home by school-aged children, providing information on sleep timing, sleep stages and 24-hour rest–activity patterns. However, wearing a device on a given night did not guarantee usable data from that night. Measures of sleep timing and sleep stage also differed between technologies, while activity-based measures provided additional information about 24-hour rest–activity patterns. These findings highlight an important gap in current feasibility assessment: successful device use should be distinguished from successful data acquisition. Future paediatric sleep studies should define measurement constructs explicitly and evaluate each modality according to the information it is intended to provide.

## Introduction

Sleep and circadian rhythms play central roles in mental and physical development across childhood and adolescence [1–3], supporting emotional regulation, memory consolidation, physical growth, and academic performance [4, 5]. In childhood, disrupted sleep and irregular sleep timing have been associated with internalising symptoms and are common in neurodevelopmental conditions, including attention-deficit/hyperactivity disorder and autism spectrum conditions [6–8]. These observations highlight the value of monitoring sleep and 24-hour rest–activity patterns during key developmental periods, particularly in children at risk of sleep or mental health difficulties, ideally under ecologically valid home conditions.

Longitudinal assessment of sleep in children nevertheless presents feasibility and acceptability constraints. Polysomnography (PSG) enables detailed physiological characterisation of sleep architecture but is resource-intensive and is poorly suited to repeated monitoring outside the laboratory [9, 10]. Actigraphy provides a lower-burden approach for repeated measurement across multiple days and nights, but sleep–wake states are inferred largely from movement and the method does not capture brain physiology [11, 12]. Sleep diaries capture subjective experience and contextual information, but remain susceptible to recall and reporting biases. Each approach therefore captures a different facet of sleep rather than providing a complete representation of sleep and 24-hour behavioural organisation.

A newer group of methods, consumer sleep technologies (CSTs), sits between specialist physiological assessment and subjective self-report. Wrist-worn trackers and portable EEG systems are relatively unobtrusive and can support repeated monitoring in the home. However, they typically rely on proprietary algorithms that are rarely validated independently and may change with soft-/firm-ware updates. In addition, much of the evidence for CST performance has been generated in adults; findings for paediatric cohorts cannot necessarily be extrapolated from adult populations because sleep architecture, movement patterns, circadian timing, and tolerance of device burden change across development [13, 14].

Paediatric evaluations of CSTs have largely focused on individual devices or individual outcome domains. For example, Meredith-Jones et al. evaluated actigraphy sleep metrics across devices and placements in 137 community-recruited children aged 8–16 years without sleep disturbance, reporting that agreement with home polysomnography depended on device placement and scoring algorithm, with wrist placement most accurate [13]. Godino et al. evaluated the Fitbit Charge HR against PSG in typically developing children aged 9–11 and found acceptable agreement for total sleep time but poorer wake detection [15]. More recently, Nestor et al. examined Fitbit wear over three to four weeks in 62 young people with acute or chronic pain (mean age 14–15 years) and reported high comfort and median compliance of 87–97% of days with more than 10 hours of wear [16]. These studies provide evidence for individual-device use but do not establish how multiple consumer modalities compare when deployed concurrently.

Portable EEG affords opportunities for low-burden recording of brain activity directly [17, 18]. Self-administered EEG-based sleep assessment has been shown to be feasible in 14 children, 93% of whom recorded complete data on at least two of three nights [19], and a wearable sleep EEG device was judged feasible and acceptable by 104 adolescents aged 11–17 years over seven nights, with 82% rating it comfortable or only mildly uncomfortable [14]. At-home monitoring protocols combining EEG with actigraphy and other measures have been described in adolescent populations [20, 21]. However, evidence concerning concurrent deployment of consumer EEG with actigraphy and digital diaries in younger, healthy school-aged children remains limited.

In parallel, continuous wearable activity data can be used to derive rest–activity rhythm (RAR) measures. These metrics characterise the regularity, fragmentation, timing, and amplitude of activity across the 24-hour cycle and provide information complementary to conventional nocturnal sleep measures [11, 22, 23]. Consumer wearables have shown promise for estimating RAR measures, with studies reporting agreement between wearable-derived metrics and those obtained from research-grade actigraphy [24, 25]. Large adolescent cohorts have further demonstrated the value of wearable-derived sleep and activity data for understanding neurodevelopment and mental health [2, 26, 27]. However, most studies have focused on sleep duration, sleep timing, physical activity, and sedentary behaviour rather than established RAR metrics [2, 27, 28]. Consequently, the utility of consumer wearables for characterising RAR in paediatric populations remains insufficiently understood, particularly in community-based samples where independent measures can be used to evaluate the behavioural relevance of wearable-derived RAR estimates.

Recent multimodal CST research has also asked whether different devices can be used in place of one another. Ravindran et al. found limited correspondence across several consumer and research-grade modalities for measures of sleep continuity and staging, while duration- and timing-related measures showed greater correspondence [29]. Their study involved older adults and people living with dementia and therefore their findings may not apply directly to children. Nevertheless, the findings indicate that a measure with the same name on different devices (for example, ‘bedtime’ entered in a diary versus a rest period detected by an algorithm) may not measure the same thing.

Across these strands of work, paediatric CST evaluation remains fragmented. Existing studies have rarely deployed several consumer modalities concurrently under the same home protocol, and the relationship between device adherence and the amount of analysable data has received comparatively little attention.

The present study addresses these gaps through a prospective pilot of multimodal sleep and rest–activity monitoring in children aged 7–13 years. Children were monitored concurrently over eight consecutive nights (a seven-day protocol) using wrist-worn actigraphy (Fitbit Inspire 3), a consumer EEG headband (Muse-S), and a structured digital sleep diary. Our primary aim was to evaluate the feasibility of this monitoring. We asked three questions: (1) How feasible is home deployment of the three modalities, and how does device wear compare with the number of nights yielding analysable data? (2) Do the modalities agree on sleep timing and sleep stages and, where they do not, what patterns of disagreement are observed? (3) Can rest–activity rhythm measures, derived from minute-level Fitbit activity data extracted with an open-source tool developed for this study [30], be related to sleep timing measured independently by the diary and Muse-S in children?

## Methods

### Study design and participants

We conducted a single-site, prospective observational study designed to evaluate the feasibility of multimodal home-based sleep monitoring in school-aged children. The study was conducted in typically developing children to assess preference, acceptability, compliance and data yield before deployment in at-risk populations. A target sample of approximately 30 participants was selected to evaluate the feasibility of sleep monitoring with multiple devices in a paediatric population and to provide initial estimates of compliance, usability and within-participant agreement across modalities, consistent with recommendations for pilot study sample sizes [31]. School-aged children were selected because this developmental period is characterised by ongoing maturation of sleep and circadian patterns while children still go to bed under caregiver supervision. Caregivers are therefore likely to help with device setup, making this a realistic test of whether families can follow a home monitoring protocol.

The study recruited children aged 7–13 years between November 2024 and February 2025 by approaching three primary schools in the Bristol area of the United Kingdom, comprising one rural and two suburban schools. Inclusion criteria were: (i) age 7–13 years at enrolment; (ii) sufficient proficiency of the English language in the child and at least one caregiver to understand and adhere to study materials; and (iii) written caregiver consent and child assent. Exclusion criteria were: (i) regular use of stimulants or sleep medication; (ii) a confirmed diagnosis of a sleep disorder; and (iii) practical constraints preventing the household from hosting study equipment for the seven-day protocol.

The study received ethical approval from the University of Bristol Faculty of Life Sciences Ethics Committee (REF: 17737). The study is reported following the STROBE guideline for observational studies (checklist in Supplementary Table S1). Caregivers provided written consent and children provided written assent before data collection. Each family received a £40 shopping voucher as a token of appreciation for their time.

### Rationale for protocol design

Device and protocol parameters for this pilot, including the Muse-S EEG headband, seven-day (eight-night) monitoring period, iPad-based digital sleep diary, and pre-recorded video instructions, were informed by patient and public involvement conducted as part of a related programme of work [32]. During PPI activities, families compared the Muse-S with a prototype adhesive EEG “patch”. 53% of families (8/15) thought the headband would be comfortable or very comfortable, and the Muse-S was therefore selected for evaluation in the present study.

### Multimodal home-monitoring protocol

Each family received a matched study kit containing the Fitbit, Muse-S, an iPad pre-loaded with the Muse app, digital diary, questionnaires and daily cognitive tasks (reported separately), printed instructions, and hair scrunchies where required to keep longer hair clear of the EEG electrodes. Pre-recorded videos demonstrated device setup before data collection; most of the videos covered the Muse-S headband. Families could contact the research team during the study, and most support calls concerned the Muse-S.

The protocol ran for seven days during a regular school week, comprising eight consecutive nights from the evening the kit was delivered to the morning it was collected. Participants wore the Fitbit continuously, day and night, removing it only for charging or water exposure. The Muse-S was applied before attempted sleep onset, with the child or caregiver connecting it to the companion application on the study iPad. The evening activity log was completed each day, and the morning sleep diary was completed within approximately 10 minutes of waking.

### Fitbit Inspire 3

The Fitbit Inspire 3 (Google Inc., USA; 17.7 g) contains a tri-axial accelerometer and photoplethysmography (PPG) sensor together with additional sensors for blood oxygen saturation, ambient light, and skin temperature. Heart-rate information was used in the present analyses. Devices were configured using a study Google account, with age, height, and biological sex entered at registration because these variables are used by the device’s proprietary algorithm.

Three data products were extracted from the Fitbit Web API using open-source code developed for this study [30]: (i) nightly sleep summaries, including bedtime, total sleep time, wake after sleep onset, and out-of-bed time; (ii) 30-second sleep-stage classifications of Wake, Light, Deep, and REM; and (iii) one-minute activity and heart-rate streams. Fitbit detects sleep automatically from movement and heart rate and does not record bedtime or out-of-bed time; its summary sets sleep-onset latency to zero, so the start of the detected sleep period is Fitbit’s sleep onset. Fitbit sleep onset and offset were taken from its 30-second staging as the first and last epochs scored as sleep within the detected sleep period (median 4 min after the start of the period); on four nights without staging, the start and end of the period were used.

### Muse-S EEG headband

The Muse-S (InteraXon Inc., Canada; 41 g) uses four dry EEG electrodes positioned at FP1, FP2, T9, and T10 and referenced to FPz. EEG was sampled at 256 Hz with 12-bit resolution. The device also contains PPG, accelerometry, and gyroscope sensors and supports approximately 10 hours of continuous recording on a charge.

Muse-S sleep summaries and 30-second stage classifications were obtained from the manufacturer’s proprietary algorithm through the companion application. The available stage categories were Wake, N1, N2, N3, and REM. For cross-device comparison, Muse N1 and N2 were combined as Light sleep to match the Fitbit stage taxonomy. Recording began when the child or caregiver started a sleep session in the Muse app. The app’s sleep analysis then identified lights-off and lights-on as the beginning and end of the sleep period (time in bed). In these data, lights-on coincided with the end of the recording on every night (165 of 165), and lights-off followed the session start by a median of 1.2 min (IQR 0.2–8.6). Sleep-onset latency (SOL) was taken from the app’s summary output; the algorithm is proprietary, but SOL corresponded closely to the time from lights-off to the first epoch scored as any sleep stage in the exported 30-s staging (median difference 0.2 min; within 1 min for 52% of recordings).

### Electronic sleep diary

The electronic diary was hosted on the Gorilla Experimental Builder (www.gorilla.sc) [33]. The evening component recorded daytime activities, while the morning component asked participants to report when they got into bed, when they attempted to sleep, when they believed they fell asleep, when they woke, and when they got out of bed. The time they attempted to sleep is referred to here as lights-off. Diary sleep-onset latency was calculated from reported bedtime (time into bed) to reported sleep time; because the headband measures latency from lights-off, latency from reported lights-off to reported sleep time was also calculated. Two Likert-scale items assessed perceived sleep quality and whether they felt refreshed in the morning. Children completed the diary independently where possible.

### Post-study questionnaire

A single post-study questionnaire was completed jointly by each child and caregiver (items worded “I/my child”) after the monitoring period. Likert-scale questions assessed device burden, overnight comfort, ease of completing daily tasks, perceived duration of the study, and clarity of the instructions. Free-text questions asked families to identify barriers, suggested changes, and other relevant experiences.

### Data processing and quality control

Sleep measures were derived at multiple temporal resolutions, including epoch-level sleep staging, nightly sleep summaries, and continuous activity measures.

Muse-S recordings were retained for analysis when the mean signal-quality score was above 0.39, the recording duration was at least 4 hours, and at least 3 hours of sleep were recorded. No validated signal-quality threshold has been published for the Muse-S; a recent validation against polysomnography in adults excluded recordings using the manufacturer’s proprietary signal assessment without reporting a cut-off [34]. The thresholds were therefore set for this study to retain as much data as possible while ensuring that retained recordings were of adequate quality for analysis. Muse epochs were aligned to the same 30-second grid used by Fitbit.

Quality-controlled nightly data were retained separately for each modality and for each pairwise modality combination. For Muse-S we report two measures of retention: the proportion of nights that passed quality control (retained-night yield) and, within each recording, the proportion of epochs with acceptable signal quality (within-night retention). This allowed device wear-time to be distinguished from retained-night yield after quality control.

### Rest–activity rhythm analysis

Rest–activity rhythms were derived from Fitbit step-count data using nonparametric circadian rhythm analysis (NPCRA), which does not assume a sinusoidal activity profile and is suitable for free-living data [35, 36].

The following measures were derived:

- **Interdaily stability (IS)**, representing the regularity of the 24-hour rest–activity pattern across days, i.e. how similar the activity profile is from one day to the next (higher values indicate more regular rhythms);
- **Intradaily variability (IV)**, representing fragmentation of the rest–activity rhythm within each 24-hour period, i.e. how often activity switches between rest and activity from hour to hour (higher values indicate more fragmentation);
- **M10**, the mean activity within the most-active 10-hour window (higher values indicate more daytime activity);
- **L5**, the mean activity within the least-active 5-hour window (lower values indicate quieter nights);
- **M10 midpoint** and **L5 midpoint**, the clock time at the centre of the M10 and L5 windows, respectively; and
- **Relative amplitude (RA)**, calculated as (M10 − L5)/(M10 + L5).

Day-varying measures (IV, M10, and M10 midpoint) were analysed using repeated-measures correlations across days within each participant, to distinguish within-participant from between-participant variation [37]. Participant-level measures (IS, L5, and L5 midpoint) were calculated from participant-level aggregates and analysed using Pearson correlations. Time-of-day variables were summarised using circular means. Each family of 24 RAR and cross-source sleep pairs was tested separately. Because L5 was zero on most days, the L5 window was frequently tied, and the original algorithm assigned the earliest tied window within a midnight-to-midnight day. We therefore ran post hoc sensitivity analyses: (i) excluding low-wear days (M10 < 5 steps/min); (ii) excluding the L5 midpoint on days when L5 was zero; and (iii) recomputing all RAR measures from the minute-level step counts using noon-to-noon days (so that each night falls within one window), defining tied L5 and M10 midpoints as the centre of the longest run of tied windows, and excluding days with fewer than 1,000 steps. Analysis (iii) was repeated with a stricter wear criterion (M10 ≥ 5). Results of all variants are reported in Supplementary Table S2.

RA was excluded from formal inferential analyses because of minimal between-participant variability and a pronounced ceiling effect (RA has a maximum of 1 and equals 1 whenever L5 is zero, so it could not distinguish between participants). The primary RAR analyses were restricted to cross-source comparisons involving diary- or Muse-derived sleep measures. Associations between Fitbit-derived RAR measures and Fitbit-derived sleep outcomes are reported only as internal-consistency checks: because both come from the same sensor and algorithm, they are expected to agree partly by construction. Only associations between Fitbit-derived RAR measures and sleep measured by another modality (diary or Muse-S) were treated as independent evidence.

Benjamini–Hochberg false-discovery-rate correction was applied separately within the prespecified cross-source analysis families at *q* = 0.05. The analysis families and the number of comparisons in each are listed in Supplementary Table S3.

### Cross-modal sleep timing analysis

Sleep timing was operationalised separately for each modality because the available measures differed across devices. The timing variables used for cross-modal comparison are summarised in Table 1. Sleep attempt was defined as the time participants tried to go to sleep: diary-reported lights-off and Muse-S lights-off. Fitbit does not record this time; the start of its detected sleep period, which Fitbit treats as sleep onset, is shown for comparison only. Sleep onset was defined as diary-reported sleep time, Fitbit-derived sleep onset, and Muse-S lights-off plus sleep-onset latency (SOL). Sleep offset was defined as the reported wake time in the diary, Fitbit-derived wake time, and Muse-S lights-on time. Out-of-bed time was available only from the diary and was not included in cross-modal comparisons.

**Table 1:** Sleep timing measures used for cross-modal comparisons.

| Construct | Diary | Fitbit | Muse-S |
|---|---|---|---|
| Sleep attempt | Reported lights-off (time tried to sleep) | Not recorded<sup>*a*</sup> | Lights-off |
| Sleep onset | Reported sleep time | Derived sleep onset (first epoch scored as sleep; Fitbit start time on most nights) | Lights-off + SOL |
| Sleep offset | Reported wake time | Derived wake time (end of the last epoch scored as sleep; Fitbit end time on most nights) | Lights-on (end of recording) |
| Out-of-bed time | Reported out-of-bed time | Not available | Not available |

<sup>*a*</sup>Fitbit detects sleep automatically and records no bedtime or sleep attempt; its summary sets sleep-onset latency to zero, so the start of its detected sleep period is Fitbit’s sleep onset.

For each comparable timing construct, pairwise differences between modalities were assessed using Bland–Altman analysis. Clock times were transformed relative to noon to avoid discontinuities around midnight. Mean bias and 95% confidence intervals were calculated from paired nightly differences. Limits of agreement were estimated using a variance-components approach to account for repeated nights within participants. Evidence for proportional bias was assessed from the relationship between paired differences and the corresponding mean values. Because most participants contributed several nights, the 95% confidence interval of the bias and the proportional-bias test were also estimated with linear mixed models including a random intercept per participant, with the pair mean entered as a fixed effect for proportional bias. Standardised effect sizes are reported for all analyses: Cohen’s d for mean differences (the Bland–Altman bias divided by the total standard deviation of the paired differences from the variance-components model, and the GEE estimate divided by the pooled standard deviation of the outcome), r for correlations, and *κ* for epoch-level agreement. Because several headband recordings ended during the night, a recording was defined as truncated if it stopped before 05:00, earlier than any diary-reported wake time (earliest 05:25). In an exploratory sensitivity analysis, truncated recordings were excluded from sleep-offset comparisons, and same-night Fitbit data were used to check whether the child was still asleep after the headband stopped (Fitbit-scored sleep with no steps, within the Fitbit sleep period). The same criterion was applied to Muse-S epochs designated as unscorable to describe whether EEG signal was lost during sleep or during movement. Because a truncated recording ends before waking, sleep-offset comparisons and models of total sleep time were also repeated excluding truncated recordings. Seven diary nights with an impossible order of reported times (lights-off before bedtime, or sleep before lights-off) were excluded from analyses using diary lights-off; retaining them with lights-off set to bedtime gave similar results (lights-off difference −2.5 min; latency difference −4.1 min). Problems described in free text (final questionnaire and morning diary notes) were coded per family as headband fit or displacement, or connection and app problems, and compared descriptively with each family’s Muse-S yield.

Generalized Estimating Equations (GEE) with an exchangeable working correlation structure were used to model repeated nightly sleep measures while accounting for within-participant correlation. Analyses were restricted to participants contributing at least three nights for the corresponding outcome. Additional models matched the start and end of each measure across modalities: diary sleep-onset latency from lights-off; time from lights-off to waking (diary) or to the end of recording (Muse-S), excluding truncated recordings; total sleep time excluding truncated recordings; and Fitbit wake after sleep onset restricted to wake between its first and last epochs scored as sleep.

### Sleep-stage agreement

Fitbit and Muse-S sleep-stage estimates were aligned at 30-second resolution. Fitbit stages were Wake, Light, Deep, and REM; Muse N1 and N2 were combined into the Light category.

Agreement was quantified using Cohen’s kappa and prevalence-adjusted bias-adjusted kappa (PABAK) [38]. Stage-specific sensitivity and specificity were calculated with Wilson confidence intervals.

Transition probability matrices were calculated across complete nights to characterise differences in the temporal structure of stage classifications.

### Feasibility and acceptability

Feasibility was operationalised using two complementary measures for each modality: (i) wear-time or diary completion, defined as the number of the eight protocol nights on which the device was worn or the diary completed, and (ii) retained-night yield after modality-specific quality-control criteria.

Likert responses were summarised descriptively using means, standard deviations, medians, and ranges. Questionnaire responses were summarised descriptively at the family level; item-level results are given in Supplementary Table S4.

Free-text responses were analysed using reflexive thematic analysis following Braun and Clarke’s approach [39, 40]. The first author generated initial codes across the dataset and iteratively developed and refined themes through repeated engagement with the responses. Consistent with reflexive thematic analysis, which treats the researcher’s interpretation as part of the analysis rather than a source of error, inter-rater reliability was not calculated [40].

## Results

### Participant characteristics and data yield

Thirty children aged 7–13 years (mean age 10.3 years, SD 1.8; 14 male and 16 female) were enrolled in the study. Two participants withdrew before data collection, leaving 28 participants who commenced the monitoring protocol. Two further participants withdrew before completing the seven-day protocol and did not contribute data to any paired analysis (one had made two headband recordings, which are included in the headband quality-control counts). Most withdrawals were because of family commitments; of the four children who withdrew, one was a boy and three were girls (participant flow in Supplementary Figure S1). Thus, 26 participants completed the protocol, yielding 156 Fitbit nights, 163 Muse-S nights and 167 diary mornings (75%, 78% and 80% of the 208 possible nights; nights beyond the eighth were not counted). Thirteen Fitbit records stored under two further participant IDs were mislabelled duplicates of other participants’ records and were removed, and diary entries with mistyped dates were re-dated from their submission timestamps (Supplementary Table S5). Fifteen children contributed at least one night with usable data from all three modalities (Table 2).

**Table 2:** Participant characteristics, device wear-time, and retained-night yield.

| Characteristic | Value |
|---|---|
| Participants completing protocol, *N* | 26 |
| Age, years (range) | 7–13 |
| Sex, *n* (male/female) | 13/13 |
| **Data availability** |  |
| Fitbit wear-time, median (IQR), nights of 8 | 7.5 (5–8) |
| Muse-S wear-time, median (IQR), nights of 8 | 7 (6–8) |
| Diary completion, median (IQR), mornings of 8 | 8 (7–8) |
| **Retained-night yield** |  |
| Valid Muse-S EEG nights, median (IQR) | 4 (2–6) |
| Fitbit–Muse-S paired nights, median (IQR) | 2 (0–5) |
| Fitbit–Diary paired nights, median (IQR) | 6.5 (3–7) |
| Muse-S–Diary paired nights, median (IQR) | 2 (0–6) |
| All three modalities, median (IQR) | 2 (0–5) |

*Notes.* Wear-time reflects nights on which the device was worn or the diary completed. Retained-night yield reflects nights surviving modality-specific quality-control thresholds. Medians are across all 26 completers, including those with no data for a device, out of eight protocol nights; nights beyond the eighth were not counted.

After signal-quality screening, 68 of the 165 Muse-S recordings (41%) were excluded. Applying the criteria in sequence, 54 nights were removed for mean signal quality of 0.39 or below, a further 10 for recording duration under 4 hours, and 4 for less than 3 hours of sleep (Supplementary Table S6). Headband displacement during sleep was frequently reported by families (see below) and is a plausible contributor. Thus, 59% of Muse-S recordings remained analysable. The impact of each quality-control criterion on night retention is reported in Supplementary Table S6.

The least-active 5h window (L5) was zero on approximately 60% of recorded days, reflecting prolonged periods of low activity during the night. RA was correspondingly at or near its theoretical ceiling for 7 of 22 participants (≥ 0.999), with negligible variability (RA SD = 0.0068), and was excluded from formal analysis.

### Feasibility and acceptability

Across the 26 completers, the Fitbit was worn on a mean of 6.0 of 8 nights (SD 2.7) and the Muse-S on 6.3 nights (SD 2.1), and the diary was completed on 6.4 mornings (SD 2.7); three children contributed no diary entries and two only one Fitbit night. Despite similar wear, only 59% of Muse-S recordings yielded analysable EEG signal.

Twenty of the 26 families (77%) completed the post-study questionnaire. Ratings of the overall experience were generally good (item means 3.75–4.40 on five-point scales; Supplementary Table S4). Families rated the Fitbit as easier to use compared with the EEG headband (mean 4.85 versus 4.00) and more comfortable (4.55 versus 3.60); few agreed that the headband disrupted sleep (mean 2.25; 15% agreed).

Qualitative responses identified instruction burden at study onset, connection and app problems, and headband comfort and fit as the principal practical barriers. Eleven families described connection or app problems, including an overnight iPad software update and a closed iPad cover that stopped recording, and six described the headband slipping, falling off or losing signal in some sleeping positions. Families’ reports of headband problems did not identify which families would produce usable recordings. The proportion of headband nights that passed quality control was 58% among families who reported fit or displacement problems, 75% among those who reported only connection or app problems, and 47% among those who reported no issues. Of the nine nights with a specific report, five had no recording, two recordings stopped early, and one was 94% unscorable. Problems therefore arose with the headband itself rather than from families disengaging from the study.

### Cross-modal sleep timing

Sleep timing differed across modalities mainly where the measures captured different events (Table 3; Figures 1 and 2). For sleep attempt, Muse-S and diary lights-off differed by only 2.8 min on average (95% CI −5.9 to 11.4; limits of agreement −65.1 to 70.6; 61 nights, 12 children). Fitbit does not record a sleep attempt: the start of its detected sleep period, which Fitbit treats as sleep onset, occurred 33.0 min after Muse-S lights-off and 47.2 min after diary bedtime, and 28.1 min after diary lights-off, similar to the diary sleep-onset latency measured from lights-off (mean 26.0 min). Under the original definition, which used diary bedtime (time into bed), Muse-S lights-off occurred 17.8 min later than diary bedtime; this reflected mainly the interval between getting into bed and lights-off (median 15 min).

**Table 3:** Cross-modal agreement for sleep attempt, sleep onset, and sleep offset.

| Construct | Comparison | Mean bias, min (*d*) | 95% CI | 95% CI, mixed model<sup>*a*</sup> | Proportional bias<sup>*a*</sup> |
|---|---|---|---|---|---|
| Sleep attempt | Muse-S vs Diary (lights-off)<sup>*c*</sup> | 2.8 (0.08) | [−5.9, 11.4] | [−7.5, 12.8] | No (*p* = 0.66; mixed 0.37) |
| *Original definition*<sup>*b*</sup> |  |  |  |  |  |
|  | Fitbit sleep-period start vs Muse-S lights-off | 33.0 (0.92) | [24.3, 41.7] | [20.9, 43.8] | No (*p* = 0.49; mixed 0.22) |
|  | Fitbit sleep-period start vs Diary bedtime | 47.2 (1.29) | [41.1, 53.3] | [35.3, 57.2] | No (*p* = 0.66; mixed 0.38) |
|  | Muse-S lights-off vs Diary bedtime | 17.8 (0.57) | [10.3, 25.3] | [8.6, 27.9] | No (*p* = 0.99; mixed 0.52) |
| Sleep onset | Fitbit vs Muse-S | 4.3 (0.10) | [−6.1, 14.7] | [−12.1, 20.1] | No (*p* = 0.34; mixed 0.26) |
|  | Fitbit vs Diary | 4.1 (0.10) | [−2.4, 10.6] | [−10.8, 15.3] | Yes (*p* = 0.040; mixed 0.094) |
|  | Muse-S vs Diary | 3.9 (0.09) | [−6.6, 14.4] | [−9.9, 16.9] | No (*p* = 0.84; mixed 0.93) |
| Sleep offset | Fitbit vs Muse-S | 25.7 (0.24) | [−0.7, 52.0] | [−0.7, 52.0] | Yes (*p* < 0.001; mixed < 0.001) |
|  | Fitbit vs Diary | −7.1 (−0.27) | [−11.5, −2.7] | [−13.9, −1.8] | Yes (*p* = 0.036; mixed 0.027) |
|  | Muse-S vs Diary | −34.9 (−0.33) | [−60.0, −9.9] | [−60.0, −9.8] | Yes (*p* < 0.001; mixed < 0.001) |
|  | Fitbit vs Muse-S, truncated excluded<sup>*d*</sup> | −12.3 (−0.36) | [−21.1, −3.5] | [−24.8, −1.5] | Yes (*p* = 0.052; mixed 0.040) |
|  | Muse-S vs Diary, truncated excluded<sup>*d*</sup> | 3.9 (0.15) | [−2.6, 10.3] | [−4.3, 11.8] | No (*p* = 0.83; mixed 0.98) |

<sup>*a*</sup>Linear mixed model with a random intercept per participant, accounting for repeated nights; the first *p* value is from ordinary least-squares regression of the difference on the pair mean. <sup>*b*</sup>Original definition of sleep attempt, using diary bedtime (time into bed) and Fitbit sleep-period start; shown for comparison. Fitbit records no bedtime or sleep attempt; its sleep-period start is Fitbit’s sleep onset, so its differences largely reflect sleep-onset latency. <sup>*c*</sup>Reported time participants tried to go to sleep (diary) and Muse-S lights-off; 61 nights, 12 participants (seven diary nights with impossible time order excluded). <sup>*d*</sup>Recordings that stopped before 05:00 excluded (Fitbit vs Muse-S, 57 nights; Muse-S vs Diary, 58 nights; 12 participants).

**Figure 1:**
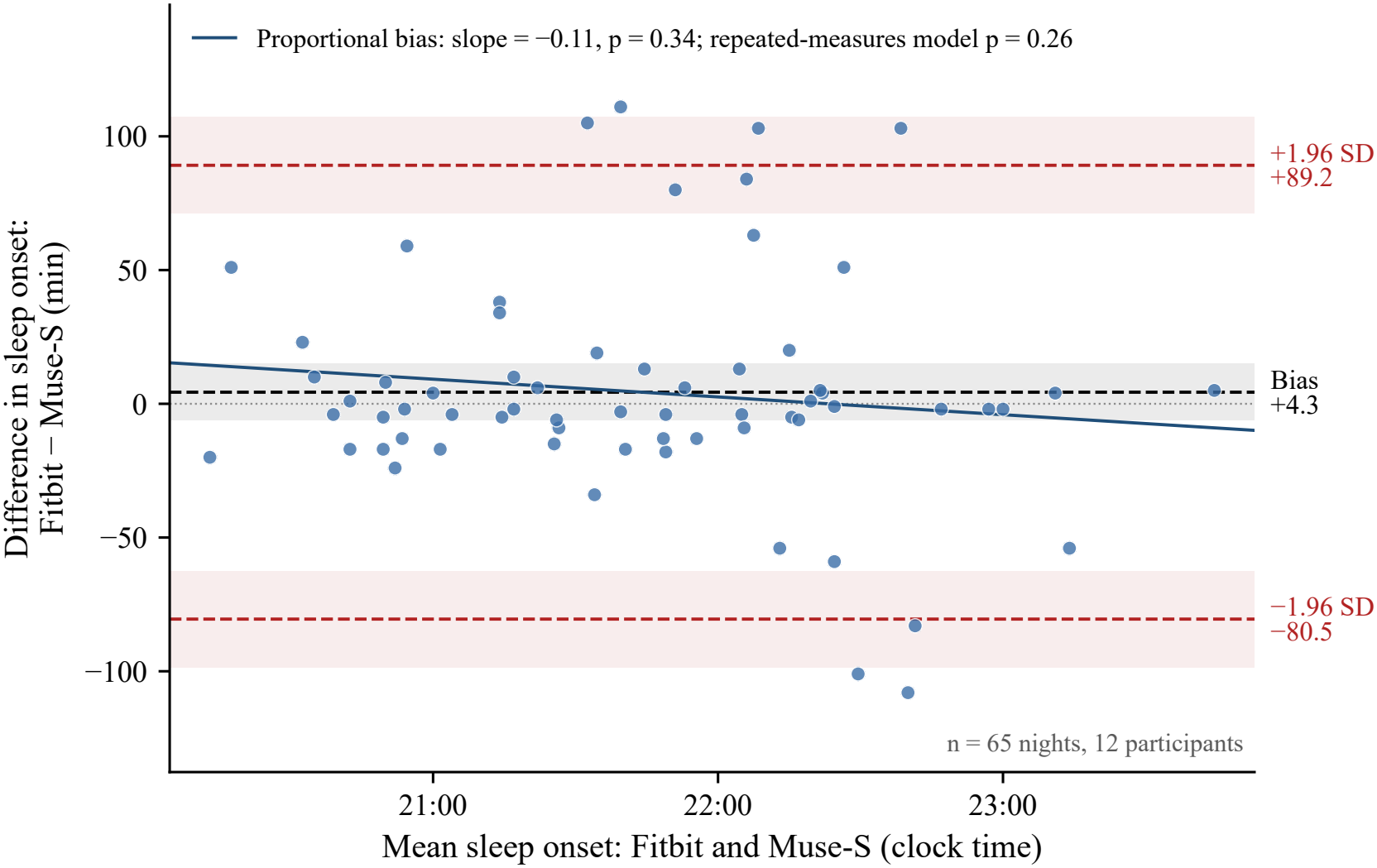
Bland–Altman plot comparing Fitbit-derived sleep onset with Muse-derived sleep onset (light-off + sleep onset latency). Mean disagreement was small (bias = 4.3 min; 95% limits of agreement: −80.5 to 89.2 min), with no evidence of proportional bias (slope = −0.11, p = 0.34; repeated-measures model p = 0.26). Fitbit sleep onset is the first epoch scored as sleep within its detected sleep period.

**Figure 2:**
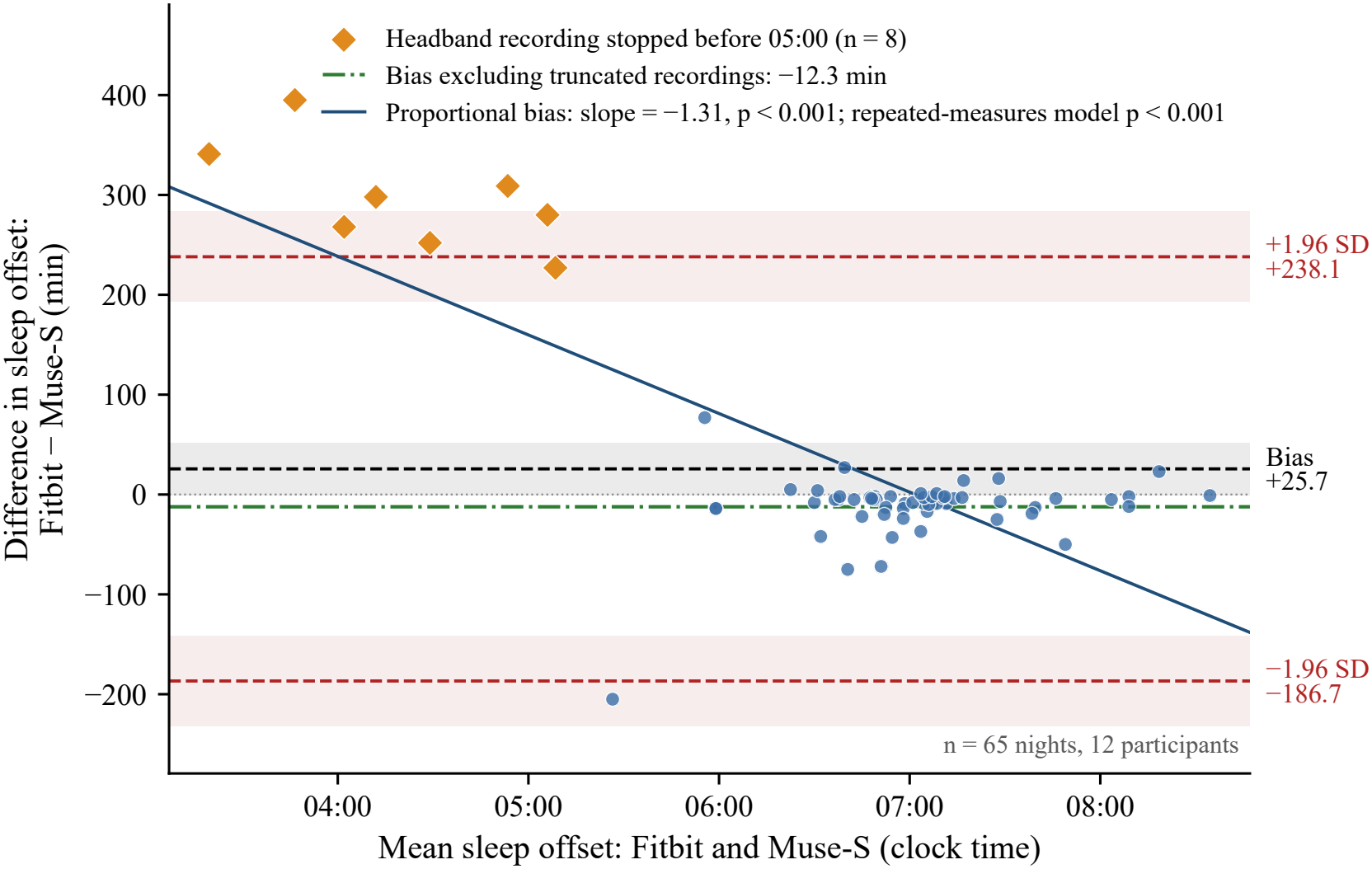
Bland–Altman plot comparing Fitbit-derived sleep offset with Muse-derived sleep-offset (light-on). Fitbit estimates occurred 25.7 min later on average than Muse estimates (95% limits of agreement: −186.7 to 238.1 min). Orange diamonds mark recordings in which the headband stopped before 05:00 (truncated; see text). Significant proportional bias was observed (slope = −1.31, p < 0.001; repeated-measures model p < 0.001), driven by the truncated recordings. The green dash-dotted line shows the bias excluding truncated recordings (−12.3 min; 95% limits of agreement −79.4 to 54.8 min). Muse-S lights-on is the end of recording.

In contrast, when evaluating sleep onset, cross-modal agreement tightened considerably (Figure 1). Fitbit-derived sleep onset differed from Muse-derived sleep onset by only 4.3 min on average (95% CI: −6.1 to 14.7 min; slope = −0.11, p = 0.34), Fitbit and diary estimates by 4.1 min (95% CI: −2.4 to 10.6 min), and Muse-S and diary sleep-onset estimates by 3.9 min (95% CI: −6.6 to 14.4 min). Accounting for repeated nights per participant widened these confidence intervals without changing the estimates (Table 3).

At the conclusion of the sleep bout, agreement deteriorated markedly (Figure 2). Fitbit-derived sleep offset occurred an average of 25.7 min later than Muse-derived times (95% CI: −0.7 to 52.0 min; the interval includes zero), accompanied by significant proportional bias (slope = −1.31, *p* < 0.001), indicating that cross-modal divergence widened systematically as a function of awakening time.

Muse-S sleep offset was also 34.9 min earlier than diary wake time (95% CI −60.0 to −9.9), whereas Fitbit and diary offsets differed by only 7.1 min (95% CI −11.5 to −2.7). No proportional bias was identified for the sleep-attempt comparisons; for sleep onset it was present only for Fitbit versus diary (slope = −0.13, p = 0.040), and not when repeated nights per participant were taken into account (p = 0.094). In an exploratory analysis, 34 of 165 headband recordings (21%; 20 children) stopped before 05:00. For 21 of the 24 such recordings with same-night Fitbit data, the Fitbit indicated at least a further hour of sleep after the headband stopped (agreement between the two definitions, *κ* = 0.89), and nine of the ten recordings excluded for lasting under 4 hours were truncated in this way. Excluding truncated recordings from the analysed pairs reduced the Muse-S–diary offset bias from −34.9 to 3.9 min (95% CI −2.6 to 10.3; limits of agreement −45.8 to 53.5), with no proportional bias (p = 0.83), and the Fitbit–Muse-S offset bias from 25.7 to −12.3 min (95% CI −21.1 to −3.5; limits of agreement −79.4 to 54.8; proportional bias p = 0.05; Figure 2). Across nights with both devices, the headband missed 25% of Fitbit-scored sleep: 11% after recordings stopped and 14% as unscorable epochs during recording. Of unscorable epochs within the Fitbit sleep period, 45% occurred while the Fitbit indicated quiet sleep and 55% during Fitbit-detected wake or movement. For sleep offset, evidence of proportional bias was observed for comparisons involving Fitbit–Muse-S, Fitbit–diary, and Muse-S–diary.

GEE models further demonstrated modality-specific differences in sleep summary measures (Table 4). Using diary-derived time in bed as the reference, Muse-S estimates were 69.7 minutes lower (95% CI −101.4 to −38.0). Using Muse-S as the reference, Fitbit estimated total sleep time as 50.7 minutes higher (95% CI 17.8–83.7) and wake after sleep onset as 38.3 minutes higher (95% CI 27.0–49.7). Diary-reported sleep-onset latency was 13.9 minutes higher than the Muse-S reference (95% CI 0.1–27.7). These differences partly reflected measures with different start or end points and recordings that stopped before waking (Table 4). Diary time in bed runs from getting into bed to getting out of bed, whereas Muse-S time in bed runs from lights-off to the end of recording; from lights-off to waking, diary and Muse-S did not differ once truncated recordings were excluded (+3.7 min, 95% CI −10.6 to 18.1). Measured from lights-off, as for the headband, diary sleep-onset latency did not differ from Muse-S (+0.4 min, 95% CI −13.5 to 14.4). Excluding truncated recordings, the Fitbit–Muse-S difference in total sleep time was 25.2 min (95% CI −10.9 to 61.2). Fitbit wake after sleep onset remained higher than Muse-S when restricted to wake within the Fitbit sleep period (+32.4 min, 95% CI 21.3 to 43.6).

**Table 4:** Population-average GEE model estimates for sleep parameters by modality.

| Sleep parameter | Reference | Intercept | Modality estimate, min (*d*) | 95% CI |
|---|---|---|---|---|
| TiB (min) | Diary | 621.3 | Muse-S −69.7 (−0.80) | [−101.4, −38.0] |
| TST (min) | Muse-S | 436.5 | Fitbit +50.7 (0.55) | [17.8, 83.7] |
| WASO (min) | Muse-S | 27.2 | Fitbit +38.3 (1.92) | [27.0, 49.7] |
| SOL (min) | Muse-S | 32.2 | Diary +13.9 (0.41) | [0.1, 27.7] |
| *Matched definitions*<sup>*a*</sup> |  |  |  |  |
| Lights-off to waking (min)<sup>*b*</sup> | Diary | 589.1 | Muse-S +3.7 (0.08) | [−10.6, 18.1] |
| TST (min)<sup>*b*</sup> | Muse-S | 458.1 | Fitbit +25.2 (0.30) | [−10.9, 61.2] |
| WASO (min)<sup>*c*</sup> | Muse-S | 27.1 | Fitbit +32.4 (1.63) | [21.3, 43.6] |
| SOL (min)<sup>*d*</sup> | Muse-S | 29.1 | Diary +0.4 (0.02) | [−13.5, 14.4] |

*Notes.* Models used an exchangeable working correlation structure to account for repeated nightly measurements. Analyses were restricted to participants contributing at least three nights per outcome. Fitbit auto-detection does not provide independent estimates of sleep-onset latency or sleep efficiency; Fitbit-based models were therefore limited to total sleep time and wake after sleep onset. <sup>*a*</sup>Start and end of each measure matched across modalities; diary TiB runs from getting into bed to getting out of bed, whereas Muse-S TiB runs from lights-off to the end of recording. <sup>*b*</sup>Recordings that stopped before 05:00 excluded (lights-off to waking: 11 participants, 51 nights; TST: 11 participants, 55 nights); for Muse-S, waking is the end of recording. <sup>*c*</sup>Fitbit wake restricted to wake between its first and last epochs scored as sleep. <sup>*d*</sup>Diary latency measured from reported lights-off, as for Muse-S; seven diary nights with impossible time order excluded (12 participants, 61 nights).

### Sleep-stage agreement

A total of 65,381 paired 30-second epochs from 70 nights (18 children), all passing Muse-S quality control, were available for Fitbit–Muse-S comparison, after excluding 6,984 epochs that the Muse-S designated as unscorable. Cohen’s kappa was *κ* = 0.40 (95% CI 0.36–0.43), with PABAK = 0.45.

Stage-specific agreement was uneven. Sensitivity for Light sleep was 0.69, while specificity was at least 0.90 for all stages except Light, for which specificity was 0.61. The largest discrepancies therefore occurred within the Light category (Figure 3).

**Figure 3:**
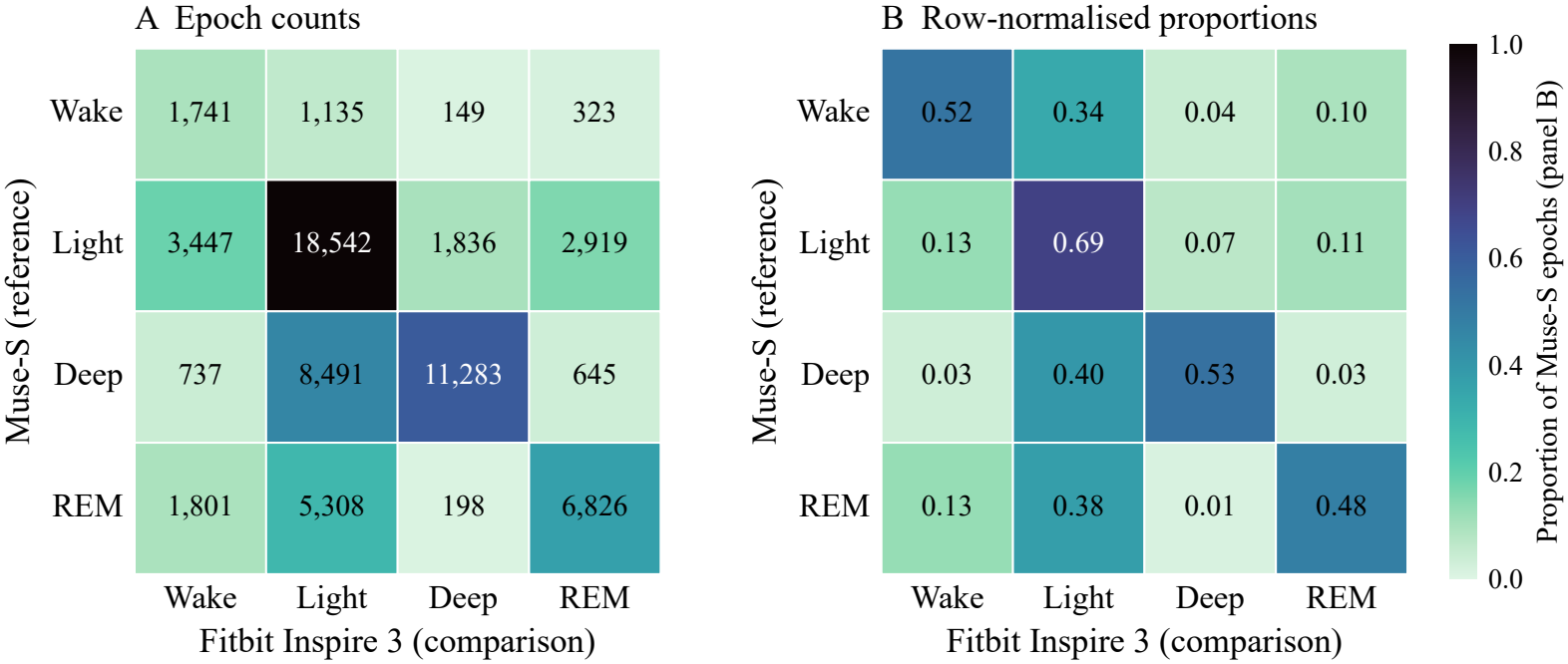
Confusion matrices comparing sleep stage classifications from Muse-S (reference) and Fitbit Inspire 3 (comparison). Panel A shows epoch-level counts, while Panel B shows row-normalised proportions. Highest agreement was observed for Light sleep (69%) and Deep sleep (53%), with notable misclassification between Light and REM sleep and between Deep and Light sleep.

Transition matrices showed differences in temporal structure between the two devices. Muse-S demonstrated transitions characteristic of EEG-derived staging, including Wake-to-N1-to-N2 sequences, relatively persistent Deep sleep, and clustered REM transitions. Fitbit showed a flatter transition structure, with high self-transition probabilities across stages, including Wake, and fewer off-diagonal transitions.

### Rest–activity rhythms

Trait-level RAR analyses included the 15 participants with at least one day on which Fitbit activity, diary and a valid Muse-S night were all available (59 days). No association survived Benjamini–Hochberg correction. The largest was between later typical L5 midpoint and later typical Muse-S bedtime (r = 0.66, p = 0.008, FDR-adjusted p = 0.18; Figure 4).

**Figure 4:**
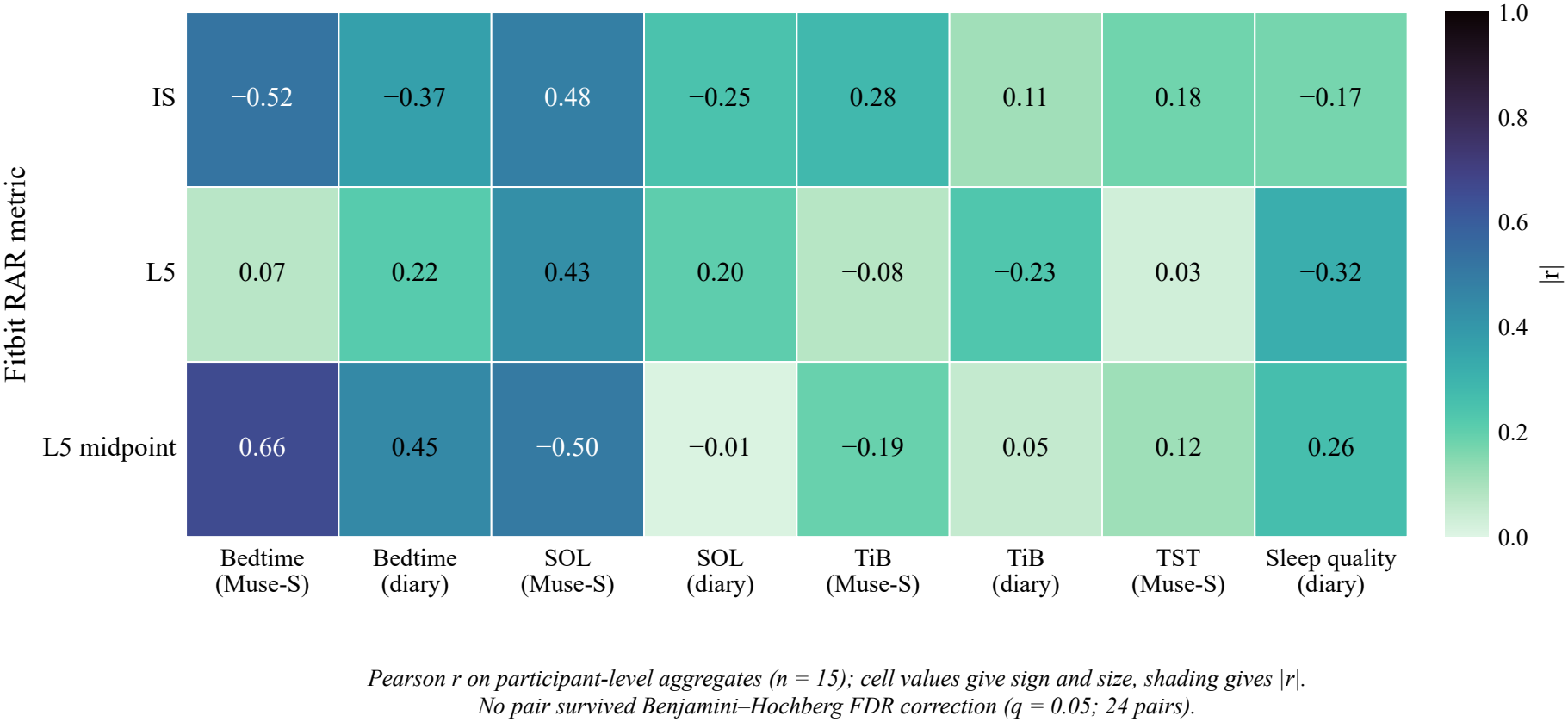
Trait-level associations between Fitbit-derived RAR metrics and cross-source sleep outcomes. Pearson correlations on participant-level aggregates (n = 15). Sign of each association is shown in the cell annotation; cell shading indicates absolute correlation magnitude (reversed *mako* colour scale). No pair survived Benjamini–Hochberg false discovery rate correction at q = 0.05 across the 24 RAR × cross-source sleep pairs (largest: L5 midpoint × Muse-derived bedtime, r = 0.66, FDR-adjusted p = 0.18). RA is omitted owing to a ceiling effect (see Methods: Rest–activity rhythm analysis). Same-source RAR × Fitbit-derived sleep pairs are reported separately as internal-consistency checks (Supplementary Figure S2).

Before correction, higher IS was also associated with earlier Muse-S bedtime (r = −0.52, p = 0.046); no other pair reached p < 0.05.

Within-participant RAR analyses showed a strong inverse association between IV and M10 (*r*_rmcorr_ = −0.75, *p* < 10^−8^). Variation in M10 midpoint was largely independent of IV (*r*_rmcorr_ = 0.09) and M10 (*r*_rmcorr_ = 0.00). No cross-source within-participant RAR–sleep association survived FDR correction across the 24 daily comparisons. The L5 midpoint × Muse-S bedtime association was also sensitive to processing. Five of the 15 participants had a typical L5 midpoint of exactly 02:30, the value assigned when the earliest window after midnight was tied at zero activity. Excluding low-wear days (M10 < 5 steps/min) gave r = 0.55; excluding the L5 midpoint on days when L5 was zero gave r = 0.01 (n = 10); and recomputing RAR measures with noon-to-noon days and tie-centred midpoints gave r = 0.39, or r = −0.07 with a stricter wear criterion (all FDR-adjusted p > 0.18). The inverse IV–M10 association was robust across all variants (*r*_rmcorr_ −0.64 to −0.75, all *p* < 10^−6^). Internal-consistency analyses using Fitbit-derived RAR and Fitbit-derived sleep measures showed that participants with more stable rhythms had earlier typical Fitbit bedtime (*r* = −0.57) and longer typical Fitbit-recorded sleep (*r* = 0.62). These analyses were not included in the primary convergent-validity framework because the variables were derived from the same sensing system. All 12 same-source associations are shown in Supplementary Figure S2; the other ten were weaker (|r| ≤ 0.44) and none had p < 0.05.

## Discussion

This prospective feasibility study evaluated concurrent home monitoring of sleep and rest–activity patterns in school-aged children using consumer actigraphy, wearable EEG, and an electronic sleep diary. Three findings are particularly relevant. First, concurrent multimodal monitoring was acceptable and could be implemented in this paediatric sample over seven days, but the amount of analysable data differed substantially between modalities. Second, the modalities showed systematic differences in sleep timing and only moderate agreement in sleep-stage estimates, indicating that similarly labelled measures should not be assumed to be interchangeable. When measures defined by the same event were compared, and recordings that stopped before waking were set aside, the modalities agreed closely on average for lights-off, sleep onset, sleep-onset latency and waking, whereas wake after sleep onset and sleep-stage classification still differed. Third, rest–activity rhythm measures could be derived from the wrist-worn activity data, but rest-timing measures were highly sensitive to processing choices, and no rest–activity measure was robustly associated with independently measured sleep timing. Together, these findings indicate that multimodal monitoring provides complementary rather than interchangeable measurements of sleep and 24-hour behaviour.

### Feasibility and retained data yield

The multimodal protocol was generally well tolerated. Fitbit and Muse-S were worn on most monitoring nights, diary completion was high, and participant and caregiver ratings indicated favourable acceptability. These findings support the practical feasibility of asking families to collect several streams of sleep-related information concurrently in the home.

However, wear time alone provided an incomplete description of data availability. Although Muse-S was worn for a mean of 6.3 nights, only 59% of recordings met the prespecified quality-control criteria, and within retained recordings a mean of 91% of epochs (median 99%) could be scored. In comparison, Fitbit generated the largest proportion of retained data and diary completion was high.

The distinction between device retention and analysable yield is important for multimodal studies because a protocol may appear feasible from adherence measures while producing substantially fewer usable physiological recordings than expected.

Qualitative responses identified technical setup, application stability, and headband fit as recurring practical issues. These observations provide plausible contributors to the lower analysable EEG yield, although families’ reports did not predict which households produced usable nights. Of note, the Muse-S was designed for adults; size and/or material adjustments to the headband could make it more suitable for children. Concurrent actigraphy was more informative: it showed that most headband recordings ending before 05:00 did so while the child was still asleep, pointing to device or recording failure (for example, a tablet software update or a closed tablet cover) rather than waking. Overnight displacement was reported by some participants, suggesting that headband positioning and comfort were relevant to data retention. The results indicate that successful home monitoring of wearable EEG involves both behavioural retention and signal-quality requirements.

This distinction has implications for reporting feasibility studies. Wear time and retained-night yield should be reported separately, particularly when multimodal protocols are used. A device can have high adherence while contributing relatively few analysable nights, and this difference directly affects the feasibility of subsequent multimodal analyses.

### Cross-modal differences in sleep timing

The comparison of sleep timing measures showed that the modalities were not simply interchangeable estimates with random measurement error, since the magnitude and direction of disagreement varied according to the sleep construct being measured. Fitbit, which records no bedtime, began its sleep period consistently later than Muse-S lights-off and diary bedtime, whereas Muse-S and diary lights-off agreed closely. Sleep offset estimates showed a different pattern, with Muse-S producing earlier estimates than both Fitbit and diary. Part of this pattern reflects definitions rather than device disagreement. Fitbit records no bedtime and treats the start of its detected sleep period as sleep onset, so its later sleep-attempt time corresponds to the sleep-onset latency of the other sources; the diary records getting into bed separately from lights-off; and the earlier Muse-S offset was driven by recordings that stopped before the child woke. Compared like for like, headband and diary lights-off differed by 2.8 min, sleep-onset latencies by 0.4 min and wake times by 3.9 min.

These differences are consistent with the fact that the modalities operationalise different events. A movement-based algorithm may identify a period of reduced activity as the beginning of sleep even when a child remains quietly awake. A diary records the child’s or caregiver’s report of the event, and caregivers may not observe when the child actually falls asleep or wakes, while the Muse-S sleep-onset estimate adds an EEG-derived sleep-onset latency to the app-identified lights-off time. In these data, Muse-S lights-on always coincided with the end of the recording, so it marks when recording stopped rather than physiological waking; an earlier Muse-S wake estimate may therefore reflect a recording that ended, or a signal that was lost (for example, if the headband moved), before the child woke or left bed. Such differences do not necessarily indicate that one system is globally more accurate; they demonstrate that the same label can represent different operational definitions.

The present findings are consistent with recent multimodal CST evidence. Ravindran et al. reported limited correspondence across modalities for several measures of sleep continuity and staging, with greater consistency for duration- and timing-related measures [29]. Their population and device configuration differed from the present study, so direct quantitative comparison is not appropriate. Nevertheless, the recurrence of measurement divergence across markedly different populations suggests that differences between modalities may be a broader feature of multimodal sleep monitoring rather than a population-specific phenomenon. Whereas Ravindran et al. demonstrated divergence across modalities in older adults and people living with dementia, the present study extends this observation to school-aged children and additionally highlights an often overlooked aspect of multimodal feasibility: differences in analysable data yield. In the present study, device wear and retained-night yield differed substantially for the EEG modality, demonstrating that successful deployment of a monitoring system does not necessarily translate into equivalent amounts of usable data. Together, these findings reinforce the importance of considering both measurement definitions and retained data yield when evaluating multimodal sleep technologies.

The results also illustrate why agreement should not be reduced to a single correlation coefficient. Bland–Altman analyses identified systematic biases that could remain obscured by correlation alone. Two modalities may rank participants similarly while producing systematically different absolute estimates. Such differences become important if thresholds, change scores, or clinically interpretable quantities are subsequently derived from CST measurements. Conversely, even where average differences were small, limits of agreement remained wide (for example, −65 to 71 min for lights-off), so agreement on a given night cannot be assumed.

### Sleep-stage agreement and physiological information

The sleep-stage comparison provided further evidence that the modalities captured related but non-identical information. Agreement between Fitbit and Muse-S was moderate (*κ* = 0.40), with PABAK providing a somewhat higher prevalence-adjusted estimate (0.45). The largest discrepancies occurred within the Light category, and the transition matrices showed differences in the temporal structure of stage predictions. Fitbit also scored about 32 min more wake after sleep onset than the headband. Because 55% of unscorable headband epochs within the Fitbit sleep period coincided with Fitbit-detected wake or movement, the headband may miss wake that Fitbit records; without polysomnography, the more accurate estimate cannot be determined.

These findings should not be interpreted as evidence that either device provides a more accurate estimate of sleep architecture. The Muse-S and Fitbit use different sensing modalities and proprietary algorithms, and neither was compared with a reference standard such as PSG in the present study (PSG itself has limitations, including an unfamiliar sleeping environment and the first-night effect). Rather, the results demonstrate that the two systems generate partially corresponding classifications while retaining device-specific temporal patterns.

This distinction is important for multimodal phenotyping. Consumer actigraphy provides repeated movement-derived estimates of sleep–wake behaviour and 24-hour activity organisation, whereas EEG-derived systems provide access to physiological information related to sleep architecture that is unavailable from movement alone. The lower retained yield of the EEG modality therefore represents a measurement trade-off: additional physiological information is accompanied by greater requirements for signal quality and device fit.

Recent evaluations of commercial sleep technologies have similarly highlighted variability in sleep-stage performance across devices [41–43]. The present study extends this measurement question to a younger paediatric population in a home-monitoring context while also demonstrating the practical difference between device wear and analysable EEG yield.

### Rest–activity rhythms and independently measured sleep

The Fitbit recordings provided a continuous 24-hour activity signal from which rest–activity rhythm measures could be derived. No rest–activity measure was associated with independently measured sleep after FDR correction. The strongest uncorrected association, between later typical L5 midpoint and later typical Muse-S bedtime (r = 0.66, n = 15), was also unstable across reasonable processing choices.

Three features of consumer step-count data probably explain this. First, children took no steps for most of the night, so L5 was zero on most days and many 5-hour windows were equally quiet; which window is chosen then depends on the algorithm rather than the child. Second, a midnight-to-midnight day splits the night in two and pairs each L5 window with the following evening’s bedtime. Third, days with very little wear produce implausible midpoints, and with 15 participants a single such day can change the result. The present data therefore do not show that consumer step counts recover rest–activity timing that relates to independently measured sleep timing in children.

This distinction is particularly important because the present study did not measure biological circadian phase. The RAR measures describe behavioural rest–activity organisation across the 24-hour day and should not be interpreted as direct measures of endogenous circadian timing. For studies using consumer step counts, we recommend defining days from noon to noon, stating how tied windows are handled, applying an explicit wear criterion, and reporting rest-timing results across these choices. To support this, the code used to derive the RAR measures, including the day boundary, tie handling and wear criteria described here, is openly available alongside the extraction code [30], so that these choices can be reproduced and applied consistently in other studies using consumer devices. Minute-level acceleration or heart-rate data, where available, would reduce the problem of tied zero-activity windows.

The strong within-participant inverse association between IV and M10 was consistent with the expected mathematical relationship between these measures and was not treated as independent evidence of cross-modal validity. Similarly, associations between Fitbit-derived RAR measures and Fitbit-derived sleep measures were treated as internal-consistency analyses because both variables originated from the same sensing system. Restricting the primary RAR analyses to independently obtained sleep measures therefore provided a more conservative assessment of whether the activity signal related to information captured by another modality.

### Complementary roles of multimodal monitoring

Taken together, the findings suggest that the value of multimodal monitoring lies less in obtaining several versions of the same sleep variable than in combining measurements that address different aspects of sleep and 24-hour behaviour. In the present protocol, wrist-worn actigraphy provided high longitudinal retention and enabled estimation of rest–activity organisation; portable EEG provided access to EEG-derived sleep-stage information but with lower analysable yield; and the electronic diary had high completion and provided subjective and contextual information that was not available from wearable sensors. The analysis of truncated recordings illustrates this complementarity: actigraphy distinguished headband recordings that stopped while the child slept from genuine waking, and once these were set aside, headband and diary wake times agreed closely.

These roles are complementary rather than hierarchical. Actigraphy is suited to repeated measurement of behavioural sleep timing, duration, and 24-hour rest–activity organisation. Portable EEG may be useful when information related to sleep architecture is required and the additional burden and lower retained yield are acceptable. Diaries remain valuable where subjective experience, perceived timing, or contextual information is relevant. The appropriate combination therefore depends on the scientific question rather than on an assumption that more sensors necessarily provide a better measurement of the same construct.

This distinction also has implications for future paediatric sleep phenotyping. Multimodal data should not automatically be merged into a single composite measure or treated as interchangeable observations of “sleep.” Measurement definitions should ideally be specified before data collection, and the contribution and failure modes of each modality should be considered when interpreting a phenotype. Reporting both wear time and analysable-night yield would also allow readers to assess the practical cost of obtaining each measurement layer.

### Implications for naturalistic paediatric sleep studies

The findings have practical implications for future home-based studies. First, feasibility assessments should distinguish recruitment and adherence from successful data acquisition and subsequent quality-controlled retention. Second, studies comparing CSTs should define the measurement construct represented by each variable rather than assuming equivalence from shared terminology. Third, multimodal protocols should preserve the modality-specific information that motivates their inclusion. For example, reducing actigraphy to a sleep-duration estimate would discard the 24-hour rest–activity information available from the same recording, while treating consumer EEG solely as another source of sleep duration would discard its physiological information. Fourth, headband recording stop times should be monitored and truncated recordings flagged separately from poor signal quality; in this study, disabling automatic tablet software updates and advising families not to close the tablet cover would have prevented some data loss. Fifth, before devices are compared, each measure should be matched to the same event, for example lights-off rather than getting into bed, and sleep-onset latency measured from lights-off.

The results also suggest that monitoring duration and data aggregation require consideration alongside device choice. The seven-day protocol generated repeated observations sufficient to derive participant-level RAR measures, but the effective number of nights available for cross-modal analyses was reduced by EEG quality control. Longer protocols may increase the amount of analysable multimodal data and improve estimation of trait-level characteristics, although this would need to be balanced against participant burden. Previous paediatric actigraphy work has similarly demonstrated that the number of nights required for reliable estimates varies according to the measure being considered [44]. Future studies should therefore consider reliability and retained yield jointly when determining monitoring duration. The measure that agreed best across modalities in this study, sleep onset, may be a particularly useful candidate for future studies relating sleep to cognition, behaviour and mental health.

### Strengths and limitations

A strength of this study was the concurrent deployment of three complementary measurement modalities under naturalistic home conditions, following co-design with children and young people. Collecting the modalities within the same monitoring period reduced the influence of between-study differences in population, protocol, and timing when examining cross-modal disagreement. The study also considered both measurement agreement and practical data yield, providing information that would be missed by a device-comparison analysis based solely on statistical agreement.

Several limitations should be considered. First, the sample was small and recruited from a single geographical area, limiting the generalisability of feasibility estimates and reducing precision for between-participant (trait-level) associations. The study was designed as a feasibility pilot and was not powered for definitive validation or clinical inference. Second, only 15 children contributed nights with usable data from all three modalities, and the number available for some cross-modal RAR analyses was smaller still. Third, the study did not include simultaneous PSG. Consequently, agreement between Fitbit and Muse-S cannot be interpreted as validation against a physiological reference standard, and the present data cannot determine which modality provides the more accurate estimate when devices disagree. In addition, support calls were not logged, so the support each family received could not be related to its data yield. Most calls, and most of the instructional videos, concerned the Muse-S, which suggests that the headband was the most demanding device to set up even with additional support.

Fourth, both Fitbit and Muse-S rely on proprietary algorithms, and specific processing procedures may change across device generations or software versions. The findings should therefore be interpreted as an evaluation of the measurement systems used in this protocol rather than as general statements about all consumer wearables or portable EEG systems. Nevertheless, some findings, such as the different definitions of bedtime used by diaries and activity-based algorithms, are likely to apply to other consumer devices. Fifth, the monitoring period was limited to seven days. Longer observation may provide more stable estimates of habitual sleep and rest–activity organisation and may allow a more direct assessment of night-to-night reliability.

Finally, the activity data used for RAR analysis were based on consumer-derived activity measures. The near-ceiling behaviour observed for relative amplitude illustrates the potential influence of sensor resolution and algorithmic processing on downstream rhythm metrics. The same applied to L5 midpoint, which depended on the day boundary, the handling of tied windows and the wear criterion. These sensitivity analyses were not prespecified. Likewise, the like-for-like timing comparisons, the exclusion of truncated recordings and of diary nights with impossible times, and the mixed-model confidence intervals were added after the initial analysis; results using all nights and the original definitions are reported alongside them. In addition, the cross-modal comparisons should not be interpreted as accuracy validation because no independent physiological reference standard was available.

### Future directions

Future studies should evaluate each consumer modality against PSG or research-grade physiological monitoring (for EEG headbands on separate nights, as headband and PSG frontal electrodes cannot easily be worn together) in larger and more diverse paediatric samples. Such studies could determine whether the systematic differences observed here reflect differences in operational definitions, algorithmic processing, or measurement accuracy. Longer monitoring periods would also permit direct assessment of night-to-night reliability and the minimum observation period required for stable participant-level phenotypes.

A further priority is to establish prespecified guidelines for combining multimodal information. Rather than treating different devices as interchangeable sources of a single sleep measure, future phenotyping frameworks could retain modality-specific measurements and integrate them according to their measurement roles. Such approaches may be particularly useful when the objective is to characterise heterogeneous sleep and rest–activity patterns in naturalistic settings, where no individual consumer modality provides a complete representation of sleep.

## Conclusion

Paediatric sleep modalities are not interchangeable. In this feasibility study, consumer actigraphy, portable EEG, and sleep diaries provided overlapping but distinct information, with differences in both analysable data yield and the measurements recovered. Once measures were matched to the same event, average timing agreed within minutes, but wake after sleep onset, sleep stages and night-to-night estimates still differed. Actigraphy provided continuous rest–activity information, although rest-timing measures derived from step counts were sensitive to processing choices, while portable EEG provided EEG-derived sleep-stage estimates with lower retained yield. Sleep diaries added subjective and contextual information. These findings support a role-based approach to multimodal paediatric sleep monitoring in which each modality is selected according to the construct of interest, and in which retained data yield is reported alongside device adherence.

## Data Availability

De-identified participant data are available upon reasonable request and confirmation of ethical use. The Fitbit extraction code used in this study (v1.0.3) is available at a public repository [30]; the code used to derive the rest–activity rhythm measures is available in a later release [30]. Statistical analyses were implemented in Python using standard open-source libraries, as detailed in the Methods.

## Ethics Statement

The study received ethical approval from the University of Bristol Faculty of Life Sciences Ethics Committee (REF: 17737).

## Author Contributions

Abiola Saka (Conceptualisation, data curation; Original draft [lead], Writing – review & editing), Zahraa Abdallah (Writing - review & editing, supervision), Marianne van den Bree (Writing - review & editing, supervision), Matt Jones (Writing - review & editing, supervision, Principal Investigator), Meg Attwood (Study design; Writing - ethics application & review), Joseph Rennie (Data curation; Writing - review), Julie Clayton (PPI coordination; Writing - review)

## Data Availability

All data produced in the present study are available upon reasonable request to the authors

## Acknowledgements

We are deeply grateful to the children and families who took part in the study, and to the families of children with copy-number variant conditions whose contributions to the PPI activities informed the protocol used in this study. We also acknowledge the efforts of Anna Sorrentino and Charlotte Dawson in kit coordination and data collection.

## References

[1] Fan Nils Yang, Weizhen Xie, and Ze Wang. Effects of sleep duration on neurocognitive development in early adolescents in the usa: a propensity score matched, longitudinal, observational study. The Lancet Child & Adolescent Health, 6(10):705–712, 2022. doi:10.1016/S2352-4642(22)00188-2.

[2] Qing Ma, Barbara J. Sahakian, Bei Zhang, Zeyu Li, Jin-Tai Yu, Fei Li, Jianfeng Feng, and Wei Cheng. Neural correlates of device-based sleep characteristics in adolescents. Cell Reports, 44(5): 115565, 2025. doi:10.1016/j.celrep.2025.115565.

[3] Panagiotis G. Anastasiades, Lucia de Vivo, Michele Bellesi, and Matt W. Jones. Adolescent sleep and the foundations of prefrontal cortical development and dysfunction. Progress in Neurobiology, 218:102338, 2022. doi:10.1016/j.pneurobio.2022.102338.

[4] Valeria Bacaro, Liesbeth Carpentier, and Elisabetta Crocetti. Sleep well, study well: A systematic review of longitudinal studies on the interplay between sleep and school experience in adoles-cence. International Journal of Environmental Research and Public Health, 20(6):4829, 2023. doi:10.3390/ijerph20064829.

[5] Angela Gomez Fonseca and Lisa Genzel. Sleep and academic performance: considering amount, quality and timing. Current Opinion in Behavioral Sciences, 33:65–71, 2020. doi:10.1016/j.cobeha.2019.08.008.

[6] Jessica R Lunsford-Avery, Falls Alison, Cary Sophia, and N. Duke Naomi. The role of sleep disturbances in the onset and maintenance of psychiatric disorders in childhood and adolescence: A review of subjective and polysomnographic findings. Current Sleep Medicine Reports, 10(2): 123–135, 2024. doi:10.1007/s40675-024-00300-0.

[7] Enise Yavuz-Kodat, Eve Reynaud, Marie-Maude Geoffray, Nadège Limousin, Patricia Franco, Frédérique Bonnet-Brilhault, Patrice Bourgin, and Carmen M. Schroder. Disturbances of continuous sleep and circadian rhythms account for behavioral difficulties in children with autism spectrum disorder. Journal of Clinical Medicine, 9(6):1978, 2020. doi:10.3390/jcm9061978.

[8] Leila Tarokh and Carolina Guiterrez Herrera. Adolescent sleep disruption: Implications for psychiatric morbidity. Current Opinion in Psychology, 2025. doi:10.1016/j.copsyc.2025.102124.

[9] Nicholas A. Donnelly, Ullrich Bartsch, Hayley A. Moulding, Christopher Eaton, Hugh Marston, Jessica H. Hall, Jeremy Hall, Michael J. Owen, Marianne B. M. van den Bree, and Matt W. Jones. Sleep eeg in young people with 22q11.2 deletion syndrome: A cross-sectional study of slow-waves, spindles and correlations with memory and neurodevelopmental symptoms. eLife, 11:e75482, 2022. doi:10.7554/eLife.75482.

[10] Heenam Yoon and Sang Ho Choi. Technologies for sleep monitoring at home: wearables and nearables. Biomedical Engineering Letters, 13:313–327, 2023. doi:10.1007/s13534-023-00305-8. URL https://link.springer.com/article/10.1007/s13534-023-00305-8.

[11] Sonia Ancoli-Israel, Roger Cole, Cathy Alessi, Mark Chambers, William Moorcroft, and C. Pollak. The role of actigraphy in the study of sleep and circadian rhythms. Sleep, 26(3):342–392, 2003. doi:10.1093/sleep/26.3.342.

[12] Michael T. Smith, Christina S. McCrae, Joseph Cheung, Jennifer L. Martin, Christopher G. Harrod, Jonathan L. Heald, and Kelly A. Carden. Use of actigraphy for the evaluation of sleep disorders and circadian rhythm sleep-wake disorders: An American Academy of Sleep Medicine clinical practice guideline. Journal of Clinical Sleep Medicine, 14(7):1231–1237, 2018. doi:10.5664/jcsm.7230.

[13] Kim Meredith-Jones, Barbara Galland, Rachael Taylor, et al. Validation of actigraphy sleep metrics in children aged 8 to 16 years: considerations for device type, placement and algorithms. International Journal of Behavioral Nutrition and Physical Activity, 21:40, 2024. doi:10.1186/s12966-024-01590-x. URL https://ijbnpa.biomedcentral.com/articles/10.1186/s12966-024-01590-x.

[14] Jessica R. Lunsford-Avery, Casey Keller, Scott H. Kollins, Andrew D. Krystal, Leah Jackson, and Matthew M. Engelhard. Feasibility and acceptability of wearable sleep electroencephalogram device use in adolescents: Observational study. JMIR mHealth and uHealth, 8(10):e20590, 2020. doi:10.2196/20590.

[15] Godino JG, Wing D, Zambotti M de, Baker FC, Bagot K, Inkelis S, and, et al. Performance of a commercial multi-sensor wearable (fitbit charge hr) in measuring physical activity and sleep in healthy children. PLOS ONE, 15(8):e0237719, 2020. doi:10.1371/journal.pone.0237719.

[16] Brittany A. Neville, Amanda M. Burns, Jordana Cohen, Bailey Darden, Chelsea Koven, Nicole Tarbell, Rachel Bain, Nicole Rao, Isabella A. Gutierrez-Colina, Natalie Shkedy, Deena Wong, and Janna Kohut. Evaluating Fitbits for assessment of physical activity and sleep in pediatric pain: Feasibility and acceptability pilot study. JMIR Formative Research, 9:e59074, 2025. doi:10.2196/59074.

[17] B. Vojnits, T. Z. Magyar, O. Szalárdy, V. Reicher, M. Takács, N. Bunford, and R. Bódizs. Mobile sleep eeg suggests delayed brain maturation in adolescents with adhd: A focus on oscillatory spindle frequency. Research in Developmental Disabilities, 146:104693, 2024. doi:10.1016/j.ridd.2024.104693.

[18] Lauren S. Keller, Maya B. Fray-Witzer, Sanna Lokhandwala, Rebecca A. Hayes, Simey Chan, Peter L. Franzen, Daniel J. Buysse, Brant P. Hasler, Jessica C. Levenson, Meredith L. Wallace, Duncan B. Clark, Ronette Blake, Grace Wilson, Margaret Kuzemchak, Maria Jalbrzikowski, and Adriane M. Soehner. Acceptability, feasibility, and day-to-day stability of a portable sleep recording device in adolescents versus young adults. medRxiv, 2025. doi:10.1101/2025.04.13.25325346.

[19] Jesper Pedersen, Martin Gillies Banke Rasmussen, Line Grønholt Olesen, Peter Lund Kristensen, and Anders Grøntved. Self-administered electroencephalography-based sleep assessment: compliance and perceived feasibility in children and adults. Sleep Science and Practice, 5:8, 2021. doi:10.1186/s41606-021-00059-1.

[20] Catherine C. Donahue, Katherine L. Smulligan, Mathew J. Wingerson, Joshua R. Kniss, Stacey L. Simon, Julie C. Wilson, and David R. Howell. Feasibility of at-home sleep monitoring in adolescents with and without concussion. Nature and Science of Sleep, 16:2257–2268, 2024. doi:10.2147/NSS.S497858. URL https://www.dovepress.com/feasibility-of-at-home-sleep-monitoring-in-adolescents-with-and-withou-peer-reviewed-fulltext-article-NSS

[21] Yousef R. Tabar, Kaare B. Mikkelsen, Nelly Shenton, Simon L. Kappel, Astrid R. Bertelsen, Reza Nikbakht, Hans O. Toft, Chris H. Henriksen, Martin C. Hemmsen, Mike L. Rank, Marit Otto, and Preben Kidmose. At-home sleep monitoring using generic ear-eeg. Frontiers in Neuroscience, 17:987578, 2023. doi:10.3389/fnins.2023.987578. URL https://pmc.ncbi.nlm.nih.gov/articles/PMC9928964/.

[22] Chenlu Gao, Shahab Haghayegh, Max Wagner, Ruixue Cai, Kun Hu, Lei Gao, and Peng Li. Approaches for assessing circadian rest-activity patterns using actigraphy in cohort and population-based studies. Current Sleep Medicine Reports, 9:247–256, 2023. doi:10.1007/s40675-023-00267-4. URL https://link.springer.com/article/10.1007/s40675-023-00267-4.

[23] A Wallace Danielle, A Johnson Dayna, Susan Redline, Tamar Sofer, and Joe Kossowsky. Rest-activity rhythms across the lifespan: cross-sectional findings from the us representative national health and nutrition examination survey. SLEEP, 46(11):zsad220, 2023. doi:10.1093/sleep/zsad220.

[24] Gehui Zhang, Robert T. Krafty, and Stephen F. Smagula. Comparison of rest-activity rhythm metrics from apple watch and actigraph devices. Sleep, page zsaf359, 2025. doi:10.1093/sleep/zsaf359. URL 10.1093/sleep/zsaf359.

[25] Fangyu Liu and Adam P. Spira. Using commercial-grade wearable devices to monitor rest/activity rhythms: Promise, potential, or peril? Sleep, 49(5), 2026. doi:10.1093/sleep/zsag045.

[26] Jordan D. Alexander, Sawyer Mills, Kelsey Sumpter, Calen J. Smith, Biplabendu Das, Ruby Fan, Ethan T. Hunt, Sandra A. Brown, Brenda L. Curtis, Kevin M. Cummins, Michael Mason, Michael C. Neale, Susan F. Tapert, Fiona C. Baker, Bernard F. Fuemmeler, and Natasha E. Wade. A systematic review of digital and wearable sensor data in the abcd study: Insights, methods, and emerging opportunities. Neuroscience & Biobehavioral Reviews, 2026.

[27] Muhammad Mahbubur Rahman. Unlocking the potential of wearable technology: Fitbit-derived measures for predicting adhd in adolescents. Frontiers in Child and Adolescent Psychiatry, 4, 2025. doi:10.3389/frcha.2025.1504323.

[28] Li Niu, Jiayi Ji, Donglan Zhang, Lihua Li, Mi Xiang, and Yan Li. Associations of fitbit measured physical activity and sedentary behavior with mental health in u.s. youth: a quantile regression analysis. Child and Adolescent Mental Health, 2026. doi:10.1111/camh.70074.

[29] Kiran K. G. Ravindran, Ciro Della Monica, Giuseppe Atzori, Marta M. Pineda, Ramin Nilforooshan, Hana Hassanin, Victoria Revell, and Derk-Jan Dijk. Are different consumer sleep technologies measuring the same essential aspects of sleep? Sleep, page zsag231, 2026. doi:10.1093/sleep/zsag231. URL 10.1093/sleep/zsag231.

[30] Abiola Saka. An Open Pipeline for Longitudinal Sleep and Activity Extraction from Fitbit Devices, November 2026. URL https://github.com/sakbioonline/fitbit-data-pipeline.

[31] A. L. Whitehead, S. A. Julious, C. L. Cooper, and M. J. Campbell. Estimating the sample size for a pilot randomised trial to minimise the overall trial sample size for the external pilot and main trial for a continuous outcome variable. Statistical Methods in Medical Research, 25(3):1057–1073, 2016. doi:10.1177/0962280215588241.

[32] Julie P. Clayton, Josephine E. Haddon, Jessica Hall, Meg Attwood, Christopher Jarrold, Lioba C. S. Berndt, Abiola Saka, Marianne B. M. van den Bree, and Matt W. Jones. Public involvement and co-design of longitudinal studies of sleep health alongside young people with rare genetic conditions. Research Involvement and Engagement, 12:113, 2026. doi:10.1186/s40900-026-00935-z. URL 10.1186/s40900-026-00935-z.

[33] Alexander L. Anwyl-Irvine, Jessica Massonnié, Adam Flitton, Natasha Kirkham, and Jo K. Evershed. Gorilla in our midst: An online behavioral experiment builder. Behavior Research Methods, 52(1): 388–407, 2020. doi:10.3758/s13428-019-01237-x.

[34] Malika Lanthier, Michael-Christopher Foti, Karina Fonseca, Caitlin Higginson, Defne Oksit, David Smith, Jean-Marc Lina, Paniz Tavakoli, Stuart Fogel, Laura B. Ray, and Rebecca Robillard. Assessing the performance of a portable electroencephalographic sleep monitor against level 1 polysomnography. Sleep Advances, 7(1):zpaf089, 2025. doi:10.1093/sleepadvances/zpaf089.

[35] Willem Witting, Irene H. Kwa, Piet Eikelenboom, Mircea Mirmiran, and Dick F. Swaab. Alterations in the circadian rest-activity rhythm in aging and alzheimer’s disease. Biological Psychiatry, 27(6): 563–572, 1990. doi:10.1016/0006-3223(90)90523-5.

[36] B. S. B. Gonçalves, Taísa Adamowicz, Fernando Mazzilli Louzada, Claudia Roberta Moreno, and John Fontenele Araujo. A fresh look at the use of nonparametric analysis in actimetry. Sleep Medicine Reviews, 20:84–91, 2015. ISSN 1087-0792. doi:10.1016/j.smrv.2014.06.002.

[37] Jonathan Z. Bakdash and Laura R. Marusich. Repeated measures correlation. Frontiers in Psychology, 8:456, 2017. doi:10.3389/fpsyg.2017.00456.

[38] T. Byrt, J. Bishop, and J. B. Carlin. Bias, prevalence and kappa. Journal of Clinical Epidemiology, 46(5):423–429, 1993. doi:10.1016/0895-4356(93)90018-v.

[39] Virginia Braun and Victoria Clarke. Using thematic analysis in psychology. Qualitative Research in Psychology, 3(2):77–101, 2006. doi:10.1191/1478088706qp063oa.

[40] Virginia Braun and Victoria Clarke. Reflecting on reflexive thematic analysis. *Qualitative Research in Sport*, Exercise and Health, 11(4):589–597, 2019. doi:10.1080/2159676X.2019.1628806.

[41] An-Marie Schyvens, Brent Peters, Nina Catharina Van Oost, Jean-Marie Aerts, Federica Masci, An Neven, Hélène Dirix, Geert Wets, Veerle Ross, and Johan Verbraecken. Performance validation of six commercial wrist-worn wearable sleep-tracking devices for sleep stage scoring compared to polysomnography. Sleep Advances, 6(2):zpaf021, 2025. doi:10.1093/sleepadvances/zpaf021. URL https://academic.oup.com/sleepadvances/article/6/2/zpaf021/8090472.

[42] Luca Menghini, Nicola Cellini, Aimee Goldstone, Fiona C. Baker, and Massimiliano de Zambotti. A standardized framework for testing the performance of sleep-tracking technology: step-by-step guidelines and open-source code. Sleep, 44(2):zsaa170, 2021. doi:10.1093/sleep/zsaa170.

[43] Vera Birrer, Mohamed Elgendi, Olivier Lambercy, and Carlo Menon. Evaluating reliability in wearable devices for sleep staging. NPJ Digital Medicine, 7:74, 2024. doi:10.1038/s41746-024-01016-9. URL https://www.nature.com/articles/s41746-024-01016-9.

[44] Christine Acebo, Avi Sadeh, Ronald Seifer, Orna Tzischinsky, Amy R. Wolfson, Andrea Hafer, and Mary A. Carskadon. Estimating sleep patterns with activity monitoring in children and adolescents: how many nights are necessary for reliable measures? Sleep, 22(1):95–103, 1999. doi:10.1093/sleep/22.1.95.

