## Supplementary material for "Multimodal, At-home Sleep Monitoring in Children: Feasibility, Cross-modal Agreement, and Complementary Measures of Sleep and Rest–Activity Rhythms using Consumer Devices": Figure 4

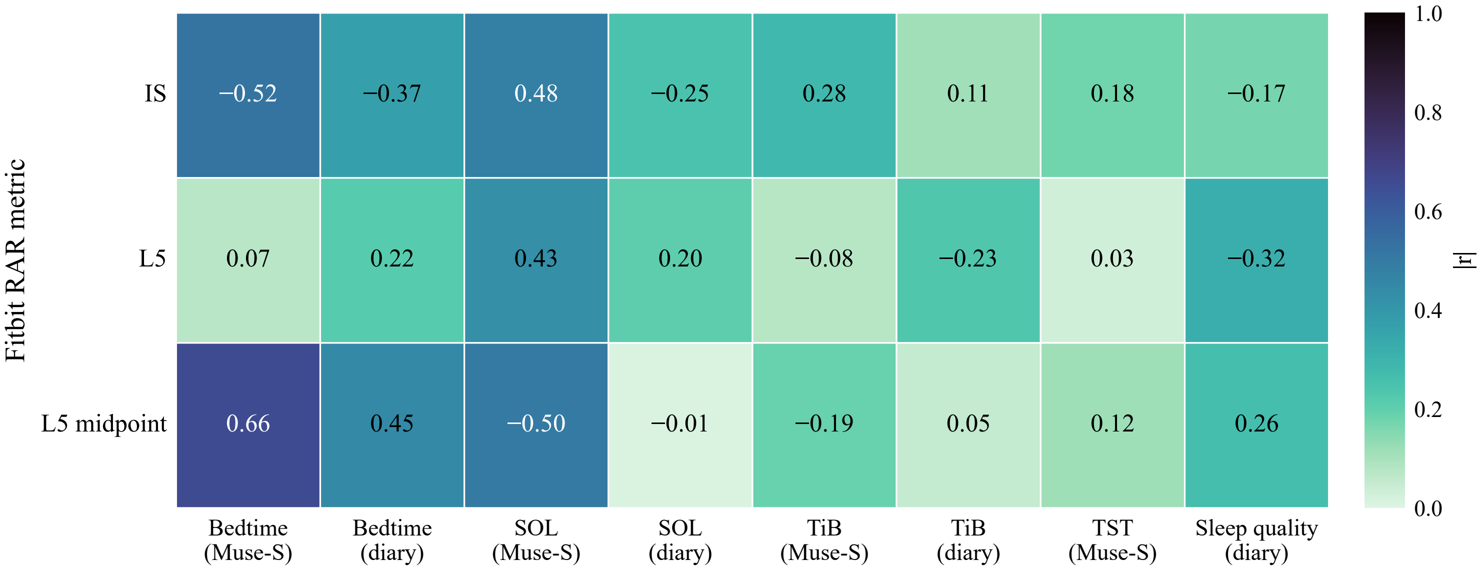


*Pearson r on participant-level aggregates (n = 15); cell values give sign and size, shading gives |r|.*
*No pair survived Benjamini–Hochberg FDR correction (q = 0.05; 24 pairs).*
