## Supplementary figures and images for "Multimodal, At-home Sleep Monitoring in Children: Feasibility, Cross-modal Agreement, and Complementary Measures of Sleep and Rest–Activity Rhythms using Consumer Devices"

### Figure 1

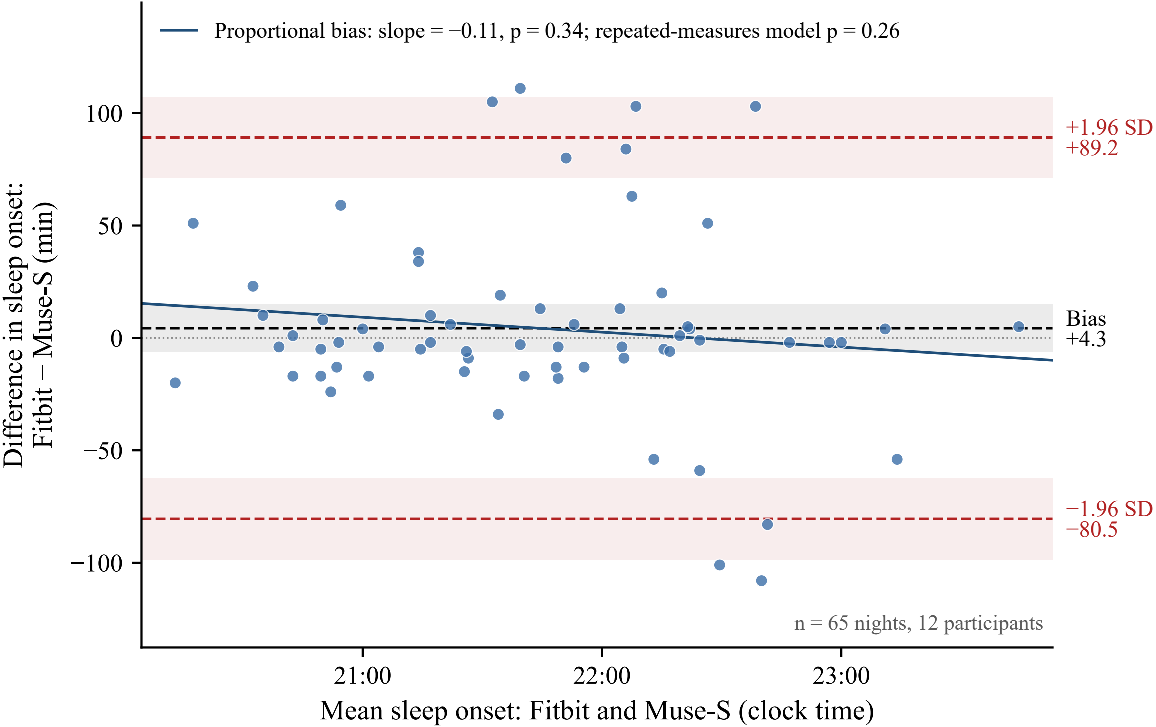

Proportional bias: slope = −0.11, p = 0.34; repeated-measures model p = 0.26
Difference in sleep onset:
Fitbit − Muse-S (min)
100
50
0
−50
−100
+1.96 SD
+89.2
Bias
+4.3
−1.96 SD
−80.5
n = 65 nights, 12 participants
21:00
22:00
23:00
Mean sleep onset: Fitbit and Muse-S (clock time)

### Figure 2

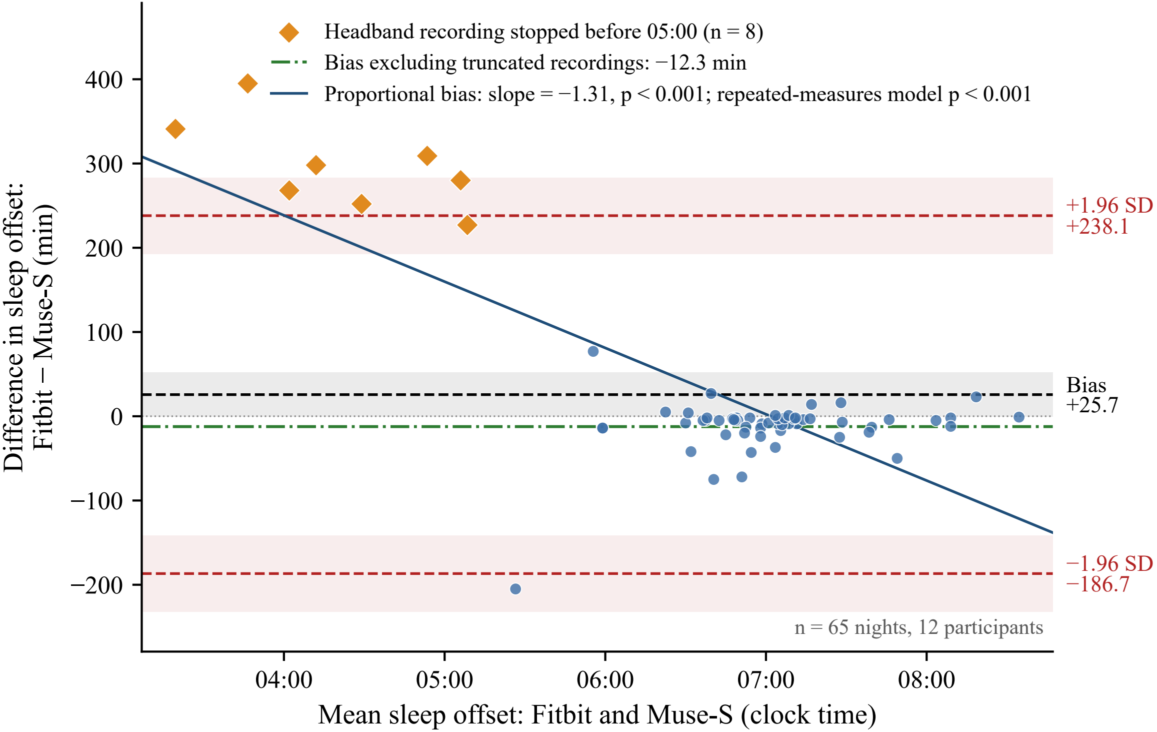

Headband recording stopped before 05:00 (n = 8)
Bias excluding truncated recordings: −12.3 min
Proportional bias: slope = −1.31, p < 0.001; repeated-measures model p < 0.001
Difference in sleep offset:
Fitbit – Muse-S (min)
400
300
200
100
0
−100
−200
+1.96 SD
+238.1
Bias
+25.7
−1.96 SD
−186.7
n = 65 nights, 12 participants
04:00
05:00
06:00
07:00
08:00
Mean sleep offset: Fitbit and Muse-S (clock time)

### Figure 3

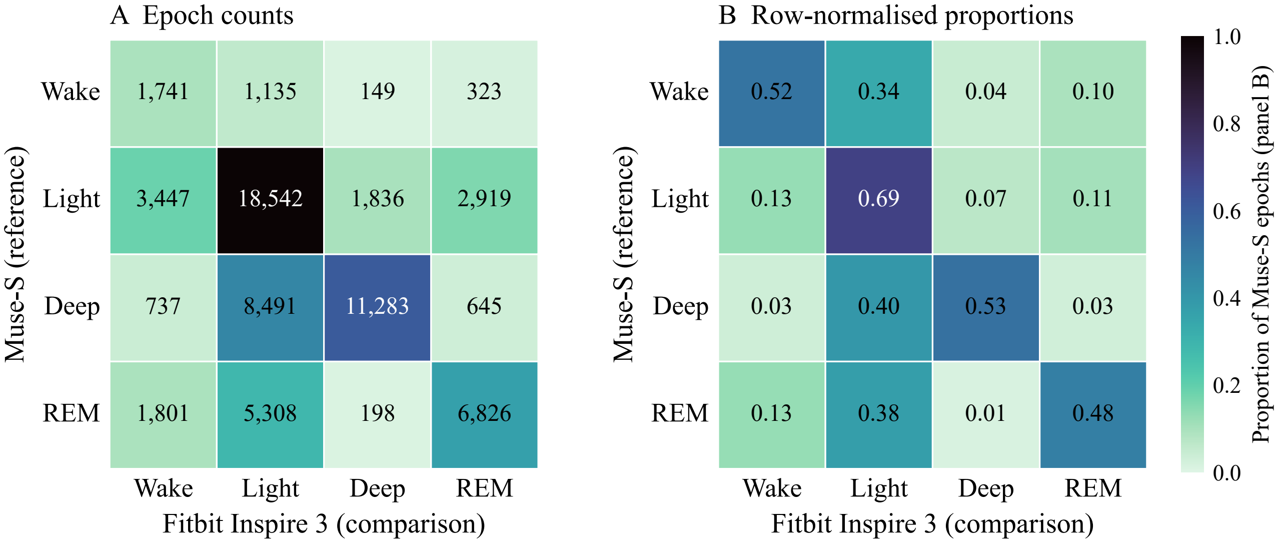

A Epoch counts
Muse-S (reference)
Wake 1,741 1,135 149 323
Light 3,447 18,542 1,836 2,919
Deep 737 8,491 11,283 645
REM 1,801 5,308 198 6,826
Wake Light Deep REM
Fitbit Inspire 3 (comparison)
B Row-normalised proportions
Muse-S (reference)
Wake 0.52 0.34 0.04 0.10
Light 0.13 0.69 0.07 0.11
Deep 0.03 0.40 0.53 0.03
REM 0.13 0.38 0.01 0.48
Wake Light Deep REM
Fitbit Inspire 3 (comparison)
1.0
0.8
0.6
0.4
0.2
0.0
Proportion of Muse-S epochs (panel B)
