## Supplementary material for "Multimodal, At-home Sleep Monitoring in Children: Feasibility, Cross-modal Agreement, and Complementary Measures of Sleep and Rest–Activity Rhythms using Consumer Devices": Supplemetary material



*Sleep Advances — Original Article*


#### Contents


**Figure S1.** Participant and data flow

**Figure S5.** Same-source associations between Fitbit rest–activity measures and Fitbit sleep

**Table S1.** STROBE checklist

**Table S2.** Rest–activity sensitivity analyses

**Table S3.** Analysis families and multiplicity correction

**Table S4.** Post-study questionnaire ratings

**Table S5.** Data corrections applied before analysis

**Table S6.** Sequential application of Muse-S quality-control criteria


*All analyses use the corrected data set (Supplementary Table S2). Night counts are among the 26 children who completed the protocol and are capped at the eight protocol nights unless stated otherwise. Abbreviations: QC, quality control; RAR, rest–activity rhythm; IS, interdaily stability; IV, intradaily variability; L5/M10, least-active 5 h / most-active 10 h; TiB, time in bed; TST, total sleep time; WASO, wake after sleep onset; SOL, sleep-onset latency; FDR, false discovery rate.*

#### Figure S1. Participant and data flow

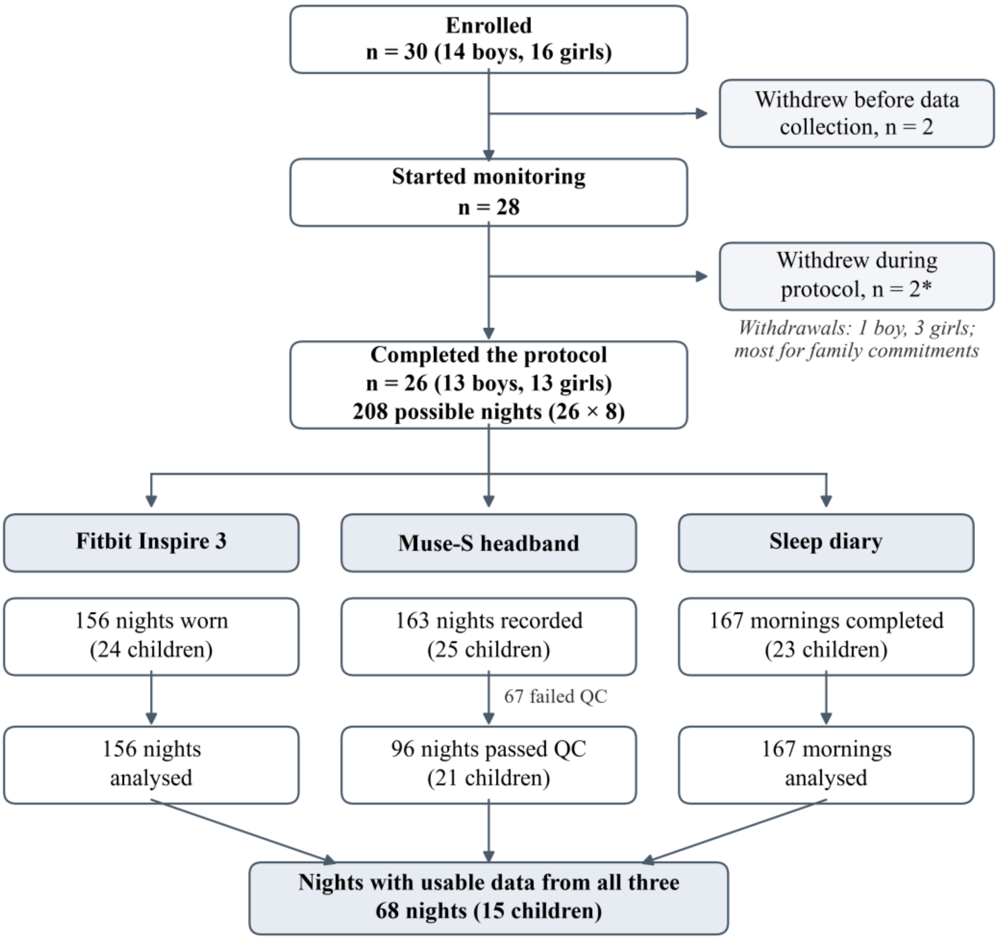



Night counts are among the 26 completers and capped at the eight protocol nights. QC = Muse-S quality control. *The 165 recordings in Supplementary Table S1 include two made by one of these children before withdrawing (one passed QC; not used in any paired analysis).

*Flow of children from enrolment to analysis and the number of nights contributed by each modality. Of the 30 children enrolled, two withdrew before data collection and two during the protocol (one boy and three girls in total; most withdrawals were for family commitments). Night counts are among the 26 completers and capped at the eight protocol nights. Muse-S quality control is detailed in Table S1. The 165 recordings in Table S1 include two made by one child who later withdrew (one passed quality control); that child contributed no Fitbit or diary data and appears in no paired analysis.*

#### Figure S2. Same-source associations between Fitbit rest–activity measures and Fitbit sleep (internal-consistency checks)

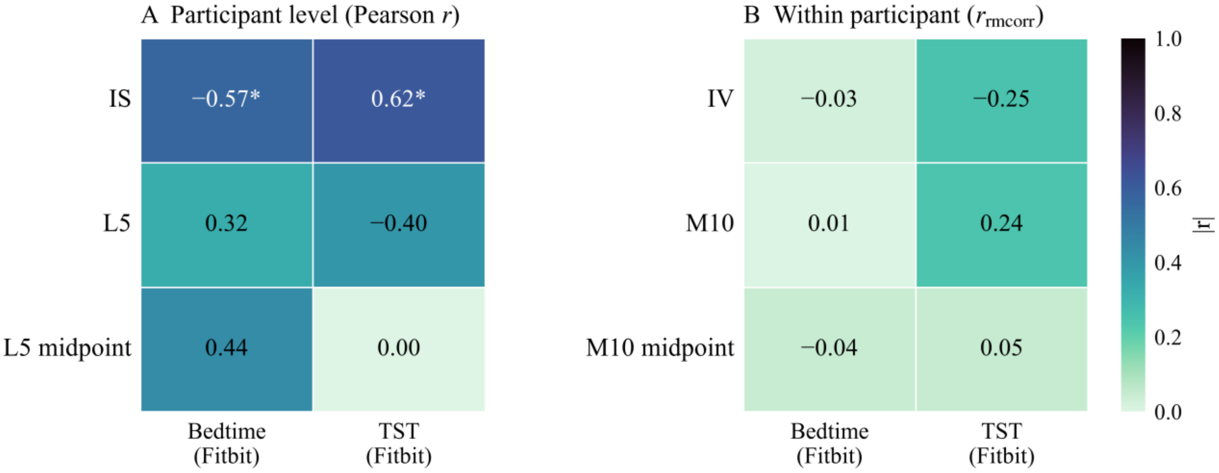


*Fitbit RAR metrics against Fitbit sleep (same sensor). $n = 15$ participants. * uncorrected $p < 0.05$; descriptive only.*

*Same sample as Figure 4 (15 participants, 59 days with Fitbit, diary and a valid Muse-S night). (A) Pearson correlations on participant-level aggregates (clock times as circular means). (B) Repeated-measures correlations across days within participants. Cell values give sign and size; shading gives $|r|$. Because the rest–activity and sleep measures come from the same sensor and algorithm, these associations are expected partly by construction; they are reported descriptively, without multiplicity correction (* uncorrected $p < 0.05$). The two associations with $p < 0.05$ (IS × Fitbit bedtime, $r = −0.57$, $p = 0.028$; IS × Fitbit TST, $r = 0.62$, $p = 0.014$) are those reported in the main text.*

#### Table S1. Sequential application of Muse-S quality-control criteria

| Quality-control step | Nights remaining | Removed at step |
| --- | --- | --- |
| Muse-S nights recorded | 165 | – |
| Signal quality > 0.39 | 111 | 54 |
| Recording duration ≥ 4 h | 101 | 10 |
| Sleep duration ≥ 3 h | 97 | 4 |
| Final analysable nights | 97 | – |

*Criteria applied in the order shown. Signal quality is the Muse app’s summary signal-quality index (0–1). Nights passing the signal-quality step at other cut-offs: 125 at 0.30, 118 at 0.35, 101 at 0.45, 94 at 0.50, 86 at 0.60. Nine of the ten recordings removed for duration < 4 h stopped before 05:00 (see main text). The 165 recordings include two made by a child who later withdrew (Figure S1).*

#### Table S2. Data corrections applied before analysis

| Source | ID | Original date | Correction | Reason |
| --- | --- | --- | --- | --- |
| Fitbit | SDP24 | 5 records | Removed | mislabelled duplicate of another participant’s data; no diary, Muse-S or step data under this ID |
| Fitbit | SDP25 | 8 records | Removed | mislabelled duplicate of another participant’s data; no diary, Muse-S or step data under this ID |
| Fitbit | SDP15 | 19/01/2025 | Re-dated to 18/01/2025 | bedtime after midnight belongs to the previous night (matches diary) |
| Fitbit | SDP30 | 08/02/2025 | Re-dated to 07/02/2025 | bedtime after midnight belongs to the previous night (matches diary) |
| Diary | SDP01 | 07/10/2024 | Re-dated to 07/11/2024 | reported date has wrong year/month; set to the night before the entry timestamp |
| Diary | SDP02 | 07/11/2011 | Re-dated to 07/11/2024 | reported date has wrong year/month; set to the night before the entry timestamp |
| Diary | SDP04 | 12/12/2024 | Re-dated to 12/11/2024 | reported date has wrong year/month; set to the night before the entry timestamp |
| Diary | SDP19 | 14/01/2005 | Re-dated to 14/01/2025 | reported date has wrong year/month; set to the night before the entry timestamp |
| Diary | SDP19 | 15/01/2005 | Re-dated to 15/01/2025 | reported date has wrong year/month; set to the night before the entry timestamp |
| Diary | SDP19 | 16/01/2005 | Re-dated to 16/01/2025 | reported date has wrong year/month; set to the night before the entry timestamp |
| Diary | SDP19 | 17/01/2005 | Re-dated to 17/01/2025 | reported date has wrong year/month; set to the night before the entry timestamp |
| Diary | SDP19 | 18/01/2005 | Re-dated to 18/01/2025 | reported date has wrong year/month; set to the night before the entry timestamp |
| Diary | SDP07 | 08/11/2024 | Re-dated to 09/11/2024 | duplicate sleep_date; entry timestamp shows it refers to the following night |
| Diary | SDP18 | 17/01/2025 | Re-dated to 18/01/2025 | duplicate sleep_date; entry timestamp shows it refers to the following night |
| Diary | SDP18 | 18/01/2025 | Re-dated to 19/01/2025 | duplicate sleep_date; entry timestamp shows it refers to the following night |
| Diary | SDP23 | 08/02/2025 | Re-dated to 09/02/2025 | duplicate sleep_date; entry timestamp shows it refers to the following night |

*Fitbit = nightly sleep summaries; Diary = morning sleep diary. Duplicated Fitbit records were confirmed as mislabelled by the study team. All analyses in the main text use the corrected data; results from the original data were first reproduced exactly.*

#### Table S3. Analysis families and multiplicity correction

| Analysis | Measures | Comparisons | Correction |
| --- | --- | --- | --- |
| Cross-modal sleep timing (Bland–Altman) | Sleep attempt, onset and offset × 3 device pairs | 9 | None (estimation; 95% CIs reported) |
| Sleep parameters (GEE) | TiB, TST, WASO, SOL | 4 | None (estimation; 95% CIs reported) |
| Sleep-stage agreement | Fitbit vs Muse-S epochs | 1 (κ, PABAK) + stage-specific | None |
| RAR × cross-source sleep, participant level (Pearson) | IS, L5, L5 midpoint × 8 diary/Muse-S outcomes | 24 | Benjamini–Hochberg, $q = 0.05$ |
| RAR × cross-source sleep, within participant (rmcorr) | IV, M10, M10 midpoint × 8 diary/Muse-S outcomes | 24 | Benjamini–Hochberg, $q = 0.05$ |
| RAR × Fitbit sleep (internal consistency) | IS, L5, L5 midpoint, IV, M10, M10 midpoint × Fitbit bedtime and TST | 12 | None (descriptive only; Figure S2) |
| Truncated recordings (exploratory) | Offset agreement with and without truncated nights | 4 | None (sensitivity analysis) |

*Cross-source outcomes: bedtime (Muse-S, diary), SOL (Muse-S, diary), TiB (Muse-S, diary), TST (Muse-S), sleep quality (diary).*

#### Table S4. Rest–activity sensitivity analyses (corrected data)

| Variant | Days | n | L5 midpoint × Muse-S bedtime, r | p | FDR p | IV × M10, rmcorr | p |
| --- | --- | --- | --- | --- | --- | --- | --- |
| Original processing | 59 | 15 | 0.66 | 0.008 | 0.18 | −0.75 | 2.3e-09 |
| Excluding low-wear days (M10 < 5 steps/min) | 56 | 15 | 0.55 | 0.032 | 0.42 | −0.70 | 2.1e-07 |
| Excluding L5 midpoint on days with L5 = 0 | 59 | 10 | 0.01 | 0.974 | 0.97 | −0.75 | 2.3e-09 |
| Recomputed: noon-to-noon days, tie-centred midpoints, ≥ 1,000 steps | 68 | 15 | 0.39 | 0.155 | 0.41 | −0.66 | 5.2e-08 |
| As above, stricter wear (M10 ≥ 5) | 67 | 15 | -0.07 | 0.817 | 0.96 | −0.64 | 1.9e-07 |

*No RAR × cross-source sleep association survived FDR correction in any variant. Same-day pairing of Fitbit, diary and valid Muse-S nights; n = participants. These sensitivity analyses were not prespecified.*

#### Table S5. Post-study questionnaire ratings (one combined child/caregiver response per family)

| Section | Item | n | Mean (SD) | Median | Range | % agree |
| --- | --- | --- | --- | --- | --- | --- |
| Overall | I/my child enjoyed taking part in this study | 20 | 3.75 (0.85) | 4 | 2–5 | 60 |
| Overall | The study requirements were fully explained to me/my child | 20 | 4.15 (0.75) | 4 | 3–5 | 80 |
| Overall | I/my child understood what I/my child needed to do each day/night | 20 | 4.40 (0.82) | 5 | 2–5 | 90 |
| Overall | The duration of the study (i.e. 8 days and nights) felt appropriate for me/my child | 20 | 3.80 (0.89) | 4 | 2–5 | 60 |
| Overall | I/my child was able to ask questions of the research team when I/my child needed to | 20 | 4.10 (1.12) | 4.5 | 1–5 | 70 |
| Overall | I/my child was able to complete the daily activities | 20 | 4.05 (0.83) | 4 | 2–5 | 80 |
| EEG headband | I/my child understood how to use and fit the EEG headband | 20 | 4.00 (0.79) | 4 | 2–5 | 80 |
| EEG headband | The EEG headband was comfortable for me/my child to wear overnight | 20 | 3.60 (0.94) | 4 | 2–5 | 60 |
| EEG headband | My/my child’s sleeping pattern was disrupted due to the EEG headband | 20 | 2.25 (0.97) | 2 | 1–4 | 15 |
| Fitbit | I/my child understood how to use and fit the actigraphy wristband | 20 | 4.85 (0.37) | 5 | 4–5 | 100 |
| Fitbit | The wristband was comfortable for me/my child to wear | 20 | 4.55 (0.83) | 5 | 2–5 | 90 |
| Fitbit | The wristband interrupted my/my child’s daily activities | 20 | 1.70 (1.26) | 1 | 1–5 | 10 |
| Cognitive tasks | The instructions were clear and I/my child understood what to do | 20 | 4.45 (0.51) | 4 | 4–5 | 100 |
| Cognitive tasks | I/my child had opportunities to practise the tasks before the main trials began | 20 | 4.35 (0.88) | 5 | 2–5 | 85 |
| Cognitive tasks | The tasks were engaging and appropriate for my/my child’s age | 20 | 2.90 (1.33) | 3 | 1–5 | 35 |
| Cognitive tasks | The tasks were the right length for me/my child | 20 | 3.35 (0.88) | 3 | 2–5 | 40 |
| Cognitive tasks | The tasks were the right level of difficulty for me/my child | 20 | 2.85 (1.18) | 3 | 1–5 | 25 |
| Sleep diary | I/my child understood what I/my child needed to do to complete the sleep diary | 20 | 4.65 (0.49) | 5 | 4–5 | 100 |
| Sleep diary | I/my child was able to complete the sleep diary each morning | 20 | 4.35 (0.81) | 4.5 | 2–5 | 90 |
| Sleep diary | The questions felt appropriate | 20 | 4.45 (0.60) | 4.5 | 3–5 | 95 |
| Activity log | I/my child understood what I needed to do to complete the activity log | 20 | 4.65 (0.49) | 5 | 4–5 | 100 |
| Activity log | I/my child was able to complete the activity log each evening | 20 | 4.60 (0.50) | 5 | 4–5 | 100 |
| Activity log | The questions felt appropriate | 20 | 4.55 (0.60) | 5 | 3–5 | 95 |

*Five-point scale: 1 = strongly disagree, 5 = strongly agree; % agree = rating 4 or 5. Negatively worded items: headband disrupted sleep; wristband interrupted daily activities. Completed by 20 of 26 families.*

### Table S6. STROBE checklist for observational studies

| Item | Section/topic | Recommendation (summary) | Location in manuscript |
| --- | --- | --- | --- |
| 1 | Title and abstract | Design indicated; informative, balanced summary | Title; Abstract |
| 2 | Background/rationale | Scientific background and rationale | Introduction |
| 3 | Objectives | Specific objectives | Introduction, final paragraph |
| 4 | Study design | Key elements of design | Methods: Study design and participants |
| 5 | Setting | Setting, locations, dates of recruitment and data collection | Methods: Study design and participants; Multimodal home-monitoring protocol |
| 6 | Participants | Eligibility criteria, sources and methods of selection | Methods: Study design and participants |
| 7 | Variables | Outcomes, exposures and their definitions | Methods: Rest–activity rhythm analysis; Cross-modal sleep timing analysis; Table 1 |
| 8 | Data sources/measurement | Sources and methods of assessment for each variable | Methods: Fitbit Inspire 3; Muse-S EEG headband; Electronic sleep diary; Post-study questionnaire; Data processing and quality control |
| 9 | Bias | Efforts to address potential sources of bias | Methods: Data processing and quality control; Discussion: Strengths and limitations |
| 10 | Study size | How study size was arrived at | Methods: Study design and participants |
| 11 | Quantitative variables | Handling of quantitative variables | Methods: Rest–activity rhythm analysis; Cross-modal sleep timing analysis |
| 12 | Statistical methods | Methods, subgroups, missing data, sensitivity analyses | Methods: Rest–activity rhythm analysis; Cross-modal sleep timing analysis; Sleep-stage agreement; Feasibility and acceptability; Tables S3–S4 |
| 13 | Participants (results) | Numbers at each stage; reasons for non-participation; flow diagram | Results: Participant characteristics and data yield; Figure S1 |
| 14 | Descriptive data | Characteristics of participants; missing data | Results: Participant characteristics and data yield; Table 2; Tables S1–S2 |
| 15 | Outcome data | Numbers of outcome events or summary measures | Results; Tables 2–4 |
| 16 | Main results | Estimates with precision | Results; Tables 3–4; Figures 1–4 |
| 17 | Other analyses | Subgroup, interaction and sensitivity analyses | Results: Cross-modal sleep timing (truncated recordings); Rest–activity rhythms; Table S4; Figure S2 |
| 18 | Key results | Summary with reference to objectives | Discussion, first paragraph |
| 19 | Limitations | Sources of bias or imprecision | Discussion: Strengths and limitations |
| 20 | Interpretation | Cautious overall interpretation | Discussion |
| 21 | Generalisability | External validity | Discussion: Strengths and limitations |
| 22 | Funding | Sources of funding and role of funders | Funding |

*Locations refer to section headings of the revised manuscript (v13).*
